# Real-world GAAD implementation for the early detection of hepatocellular carcinoma (REVISE HCC): a phase 4 biomarker validation

**DOI:** 10.64898/2026.11.30.26369148

**Authors:** Christopher Mysko, Stephanie R Landi, Azita Rajai, Oliver Street, Katherine Siaoa, James Nadin, Kevin Kuriakose, Huw Purssell, Elliot Jokl, Steven Rodrigues, Martin Ivor Prince, A. Joy Allen, Neil A Hanley, Karen Piper Hanley, Varinder Singh Athwal

**Affiliations:** Manchester University NHS Foundation Trust; University of Manchester; Manchester Academic Health Science Centre; Vocal; Roche Diagnostics Limited; University of Birmingham; University Hospitals Birmingham NHS Foundation Trust

**Author notes:** Corresponding author: Dr Varinder Athwal, 3.020 AV Hill Building, University of Manchester, M13 9PT.

**Keywords:** hepatocellular carcinoma, surveillance, cirrhosis, GAAD, biomarker, ultrasound, early detection, real-world, health inequalities, health equities diagnostic accuracy, blood-based surveillance

## Abstract

**Background & aims:** Hepatocellular carcinoma (HCC) is the third leading cause of cancer death worldwide and its incidence is rapidly growing. Surveillance with ultrasound (US) ± α-fetoprotein (AFP) is constrained by limited early-stage sensitivity, operator dependence and low coverage. Better strategies are urgently needed to widen access to curative treatment. GAAD is a biomarker algorithm with promising performance for early-stage HCC in phase 2–3 studies. We aimed to prospectively evaluate GAAD in real-world surveillance, in a paired diagnostic accuracy study against routine care.

**Methods:** Patients aged ≥18 years with cirrhosis or at-risk chronic hepatitis B undergoing HCC surveillance per international guidance were included. GAAD was implemented alongside US and AFP 6-monthly. Any positive index test triggered confirmatory multiphase contrast-enhanced imaging, providing a synchronised reference standard. Diagnostic accuracy across strategies was assessed against HCC as the target condition and compared within subjects.

**Results:** In total, 657 patients were enrolled and followed for a median of 25.3 months and 4 surveillance episodes. HCC developed in 31 patients (2.46 per 100 person-years). For early-stage tumours (25, 81%), GAAD demonstrated very good discrimination (AUC 0.88) and matched US sensitivity (76% vs 74%), at lower specificity (81% vs 96%); combined US+GAAD missed no cases and was significantly more sensitive than US+AFP (p=0.011), at specificity 77%. GAAD-containing strategies significantly increased false-positive rates over routine care (all comparisons p<0.001). GAAD provided excellent discrimination in viral disease (AUC 0.98) and good in non-viral (AUC 0.84).

**Conclusions:** GAAD matched US on early-stage sensitivity and offered early-detection gains in combination, though at significantly higher false-positive rates. As a standardised blood-based strategy, GAAD could widen surveillance coverage, particularly where US access is limited.

**Impact and implications:** In this phase 4 prospective real-world validation, GAAD maintained very good discrimination, matching US on early-stage sensitivity, with early-detection gains in combination. GAAD, alone or as an adjunct to US, significantly increased false-positive rates. Definitive trials and further real-world evidence are needed to establish the impact on survival and cost-effectiveness. If borne out, an accessible and standardised blood-based strategy could widen coverage where US is limited, though defining the most suited populations and optimal surveillance pathway remains a collective endeavour.

**Highlights:**

- This is the first phase 4 prospective real-world validation of GAAD in a representative, mixed-aetiology surveillance population not enriched for HCC.
- GAAD matched US on early-stage sensitivity; combination US+GAAD missed no early-stage disease and was significantly more sensitive than US+AFP.
- GAAD-based strategies had significantly higher false-positive rates over routine care.
- US performance for early-stage HCC exceeded historical benchmarks, reinforcing the value of high-quality US surveillance.
- High adherence to 6-monthly testing (79% coverage by blood tests, 85% by surveillance imaging) ensured high internal validity of diagnostic performance estimates.

**Visual abstract:** Real-world GAAD implementation for the early detection of hepatocellular carcinoma (REVISE HCC): a phase 4 biomarker validation

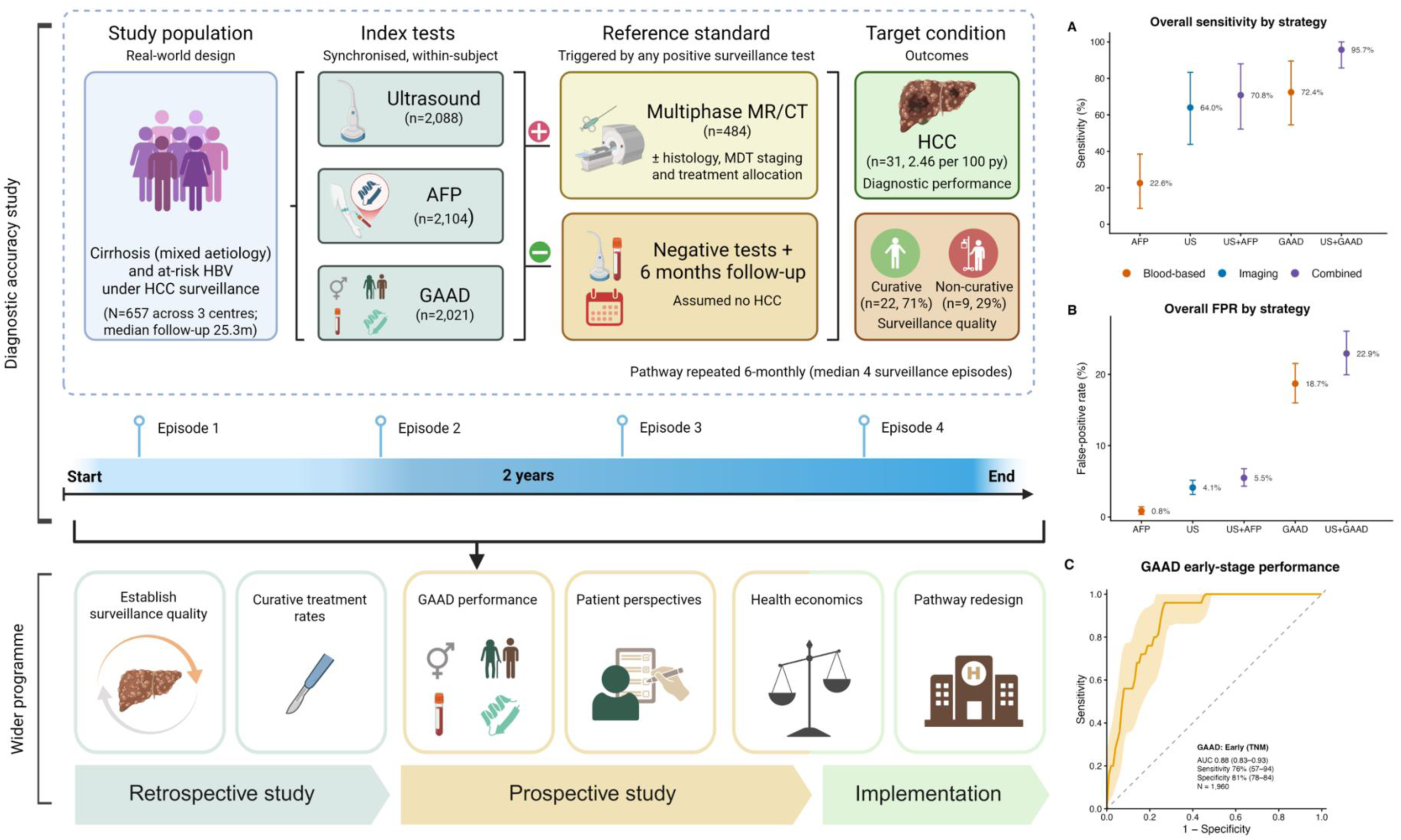

## Introduction

Early detection of cancer is a global priority to widen access to curative treatment, reduce avoidable deaths and minimise treatment-related costs.^1^ Hepatocellular carcinoma (HCC), the most common primary liver cancer, is the third leading cause of cancer death worldwide, and its incidence is rapidly growing in Western populations.^2^ Cirrhosis is the predominant risk factor, with a notable aetiological shift from viral hepatitis to steatotic liver disease driven by harmful alcohol use and metabolic dysfunction.^3^ The rising prevalence of chronic liver disease is expanding the at-risk population and serves as a barometer of wider societal conditions that disproportionately affect underserved groups.^4,5^ Despite the improving landscape of curative therapies for HCC, the global 5-year survival remains low at approximately 18%.^2^ Tumour stage largely determines prognosis, and early detection can increase 5-year survival to greater than 70%.^3^ Therefore international guidance recommend 6-monthly surveillance with ultrasound (US) with or without α-fetoprotein (AFP) serological testing for at-risk groups.^6–8^

HCC surveillance improves early detection, access to curative treatment and survival.^9^ Yet there has been a lack of innovation for decades. Current strategies have limited sensitivity for early-stage HCC, 45% for US, with improvement to 63% for combined US+AFP, contributing to curable cancers being missed.^10^ Furthermore, concerns remain about the harms of surveillance, including the burden of false positives (8% for US, rising to 16% for US+AFP).^6^ These conditions have led to near-universal underuse and inequitable provision of surveillance, compounded by a lack of funding and infrastructure.^11^ There is an urgent unmet need to improve the effectiveness of surveillance. Developing accurate blood-based strategies could strengthen surveillance where radiology capacity is stretched or difficult to access, bringing care closer to patients and widening coverage.^12,13^

GAAD is an emerging biomarker algorithm for early-stage HCC detection, combining age and sex with two serological tumour markers: AFP and protein induced by vitamin K absence II (PIVKA-II, also des-γ-carboxy prothrombin). It streamlines the three-biomarker GALAD, which additionally includes lens culinaris agglutinin-reactive AFP (AFP-L3). GAAD demonstrates promising sensitivity for HCC detection in phase 2 (case-control) and phase 3 (retrospective) validation studies.^14–16^ Pooled analyses suggest performance that is competitive with US, with no clear advantage from the addition of AFP-L3.^16,17^ However, these estimates derive mostly from phase 2 case-control studies in predominantly viral hepatitis populations, with a risk of overestimating performance, particularly specificity. Despite commercial availability, GAAD remains untested prospectively and real-world evidence is required to understand performance.

To address this evidence gap, we aimed to prospectively evaluate GAAD against current best-practice surveillance strategies in a mixed-aetiology population, comparing diagnostic performance and assessing clinical utility in a phase 4 biomarker validation.

## Methods

### Study design

REVISE HCC is a real-world prospective diagnostic accuracy study comparing GAAD with routine care (US±AFP) within subjects, for the early detection of HCC in an at-risk population (registration: NCT05971108; ethical approval: 23/LO/0851). We followed a predefined protocol,^18^ with design and reporting informed by the NICE real-world evidence framework.^19^ The study ran across three centres – Manchester Royal Infirmary, Wythenshawe Hospital and North Manchester General Hospital – within a single NHS Trust serving Greater Manchester, UK. This Trust provides a tertiary hepatopancreatobiliary (HPB) service to a regional population (∼3 million), including HCC treatment and transjugular intrahepatic portosystemic shunt but not transplantation. Recruitment commenced January 2024, with 2.7 years of follow-up to September 2026.

### Participants

Patients with cirrhosis of any aetiology or at-risk chronic hepatitis B (HBV) undergoing HCC surveillance per international guidance were invited to participate.^6–8^ Eligible patients were aged ≥18 years with any of: Child-Pugh A or B cirrhosis, or Child-Pugh C eligible for transplantation; HBV with METAVIR fibrosis stage ≥F2, or age ≥40 years with a family history of HCC; or ≥F3 deemed appropriate for surveillance on individual risk assessment. Exclusions were previous HCC, Child-Pugh C cirrhosis ineligible for transplantation, pregnancy or breastfeeding, and lack of capacity to consent. HCC risk was determined by fibrosis stage at surveillance entry (histology > liver stiffness measurement > clinical diagnosis). Consecutive patients in stable cirrhosis clinics were enrolled with informed consent. To widen research access for underserved groups we provided translated study materials and additional time to support engagement.^19^ Baseline data included demographics, liver disease characteristics, performance status and health-related quality of life (EQ-5D-5L).^20^

### Procedures

GAAD was integrated into the hospital laboratory and IT infrastructure, with electronic requesting as part of the usual clinical workflow. AFP and PIVKA-II assays were run in batches on a cobas^®^ analyser in an ISO-15189-accredited central laboratory, with samples transferred from peripheral centres.

GAAD was implemented in parallel with routine surveillance (US+AFP) 6-monthly, with scans and blood tests synchronised. Patients on vitamin K antagonists (e.g. warfarin) received routine surveillance alone due to known PIVKA-II elevation. Positive surveillance tests were pre-specified: GAAD score ≥2.57 (manufacturer-recommended); AFP ≥10 kU/L (12.1 ng/mL, UK clinical cut-off); ultrasound lesion ≥10 mm not definitely benign, or new portal or hepatic vein thrombus (guideline-recommended).^8,21^ Any positive test triggered confirmatory imaging with liver-protocol contrast-enhanced multiphase magnetic resonance (MR) or computed tomography (CT). Suspected HCC was referred to the HPB multidisciplinary team (MDT) for staging and treatment allocation.^8^ The reference standard combined confirmatory imaging, histology and MDT adjudication. A surveillance database tracked patients and co-ordinated tests; a Pathway Navigator supported engagement.

Scans were reported by sonographers or radiologists as part of routine care, mostly with specialist experience in HCC interpretation. US was de facto blinded to the blood and MR/CT results; reporting was not standardised, but the corresponding Liver Imaging Reporting and Data System (LI-RADS) category (US-1, US-2, US-3) and visualisation scores (A, B, C) were derived from report information.^21^ LI-RADS was used for standardised MR/CT reporting.^22^

### Outcomes

HCC was the primary outcome and target condition to assess diagnostic accuracy, with confirmation by histological assessment or non-invasive imaging criteria in cirrhosis as per guidance.^6,8^ Diagnostic imaging criteria included probable (LR-4) and confirmed (LR-5) lesions, and tumour in vein (LR-TIV); uncertain cases were resolved by specialist MDT consensus. HCC was staged by tumour node metastasis (TNM) and Barcelona Clinic Liver Cancer (BCLC).^23,24^ Early-stage diagnostic accuracy was defined by TNM (stage I–II; T1a–T2, N0M0), given tumour burden is the dimension a surveillance test can influence, whereas BCLC incorporates liver function and performance status, providing a prognostic stage.

Secondary outcomes included allocation to curative treatment (percutaneous ablation, surgical resection, stereotactic ablative radiotherapy [SABR] or transplantation), a clinical endpoint mapping to longer-term outcomes. Surveillance quality was measured by adherence and discontinuation.

### Statistical analysis

This pragmatic real-world phase 4 validation study was powered on the difference in false-positive rates, given the low annual incidence of HCC (1–3%). Assuming 0.16 for US+AFP and 0.10 for GAAD,^10,17^ at 80% power and a two-sided α of 0.05, a sample size of 495 tests was required to detect this difference. Assuming at least one surveillance episode per patient, a recruitment target of >600 patients was set to allow for attrition and incomplete testing. Analyses were performed in R (version 4.4.0). Continuous variables are summarised as median (IQR) and categorical variables as n (%).

Five surveillance strategies were compared: AFP, GAAD, US, US+AFP and US+GAAD. For combinations, a result was positive if either component was positive. Index tests (AFP, GAAD, US) were classified against the reference standard for the target condition (HCC), ascertained within 6 months; tests were excluded where HCC status was inconclusive (Methods S1). In the absence of confirmatory imaging, no HCC was assumed where follow-up was ≥6 months and surveillance tests including US were negative. Sensitivity, specificity, positive predictive value (PPV), negative predictive value (NPV) and area under the receiver operating characteristic curve (AUC) were calculated. AUC was calculated across all thresholds for continuous tests (AFP, GAAD), and as a single operating point ([sensitivity + specificity]/2) for binary tests (US and combinations). A patient-clustered bootstrap (10,000 resamples) calculated 95% confidence intervals (CIs) for all diagnostic accuracy estimates and two-sided p values for paired comparisons of sensitivity and false-positive rate (1 − specificity) between strategies.

Among patients classified as no HCC, peak GAAD score was modelled on baseline characteristics by multivariable linear regression, omitting age and sex as algorithm components. Standardised coefficients (per 1 standard deviation [SD]) with 95% CIs are reported. Surveillance adherence was assessed using proportion of time covered (PTC), a longitudinal measure accounting for test timing (Methods S2).^25^ Cumulative HCC incidence by baseline aMAP category (low, medium or high) was estimated with competing-risks methods (death as a competing event) and compared using Gray’s test.^26^

## Results

Between January 2024 and August 2025, 946 patients were assessed and 657 enrolled (70%; Figure 1). The median follow-up was 25.3 months (IQR 19.6–28.1) with a median of 4 (IQR 3–4) surveillance episodes. Overall, 31 patients were diagnosed with HCC (4.7%; incidence 2.46 per 100 person-years, 95% CI 1.67-3.49), 582 (89%) were classified as no HCC and 44 (6.8%) as inconclusive. Among those diagnosed, early-stage disease was identified in 25 (81%) by TNM (I–II) and 20 (65%) by BCLC (0–A). Curative treatment was allocated in 22 of 31 (71%) and received in 19 of 30 (63%), with one case awaiting treatment.

**Figure 1:**
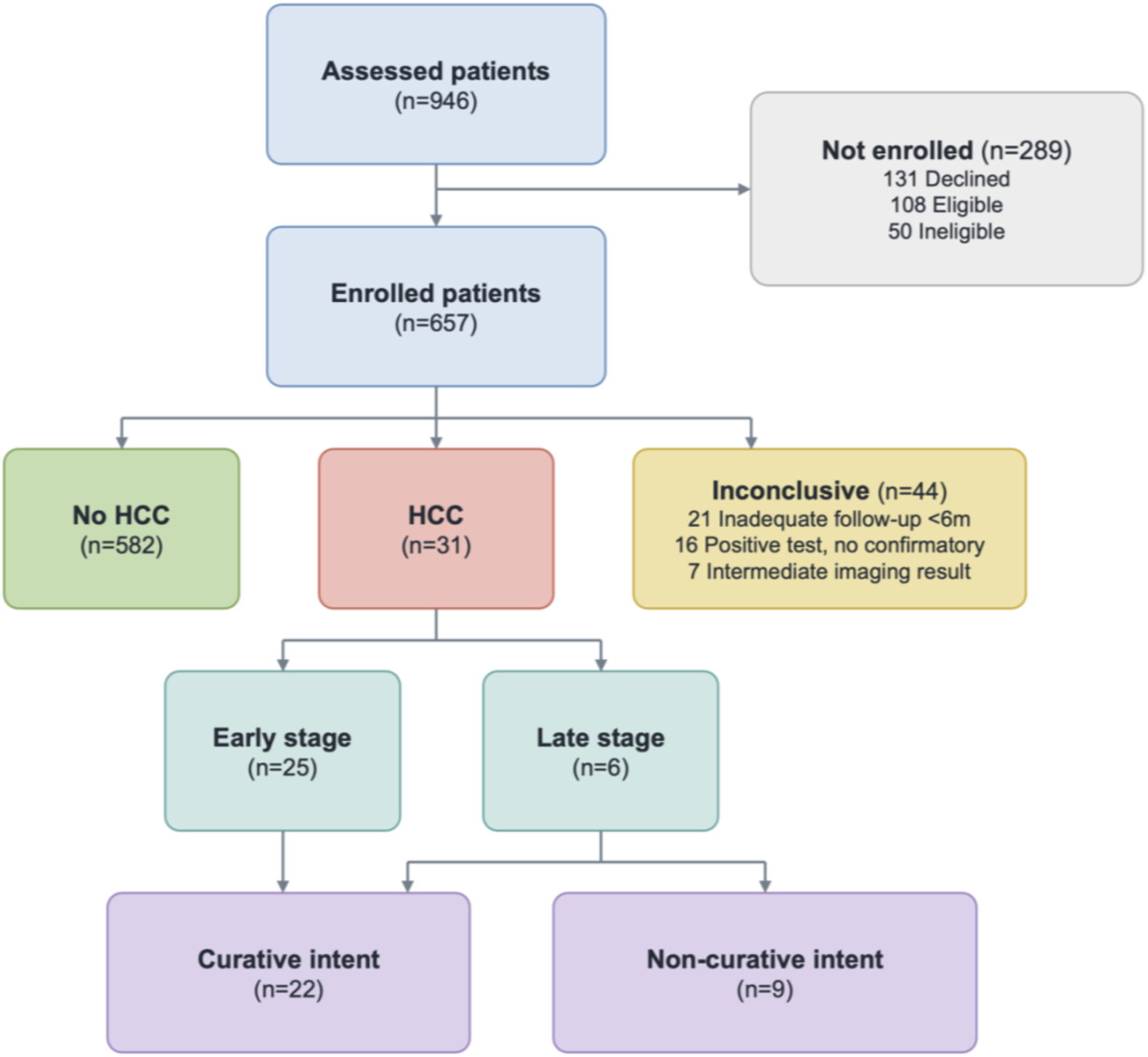
STARD flow diagram of participants through the REVISE HCC study. Between January 2024 and August 2025, 946 patients were assessed and 657 enrolled (70%); 131 declined (14%), 108 were eligible but not enrolled (11%) and 50 were ineligible (5.3%). At study end, patients were categorised as no HCC (n=582, 89%), HCC (n=31, 4.7%) or inconclusive (n=44, 6.8%). The inconclusive group reflected inadequate follow-up (<6 months), a positive test without confirmatory imaging or an intermediate imaging result, often in the context of disengagement or death. HCC developed in 31 patients (2.46 per 100 person-years), with early diagnosis (TNM I–II) achieved in 25 (81%) and curative treatment allocation in 22 (71%). HCC, hepatocellular carcinoma; STARD, Standards for Reporting of Diagnostic Accuracy Studies; TNM, tumour node metastasis.

Demographics reflected a typical HCC surveillance population (Table 1) – median age 63 years (IQR 56–71), predominantly male (61%), ethnically diverse (17% non-white), often living in high socioeconomic deprivation (62% IMD decile 1–3), with good performance status (83% ECOG 0–1) and health-related quality of life (median EQ-5D-5L utility index 0.79). Notably, 60% belonged to at least one underserved group (Table S1), spanning translation needs, veterans, homelessness and criminal justice system involvement, alongside alcohol and substance use. Liver disease was predominantly compensated cirrhosis (91% F4/cirrhosis, 94% Child-Pugh A), with alcohol-related liver disease (ALD, 37%), metabolic dysfunction-associated steatotic liver disease (MASLD, 29%) and cured hepatitis C (HCV, 18%) the most common aetiologies; a small proportion had HBV (14 cases, 2.1%). Detailed HCC characteristics are provided in Table S2.

**Table 1:** Cohort characteristics by HCC status.

| **Characteristic** | **Overall**<br>N = 657<sup>1</sup> | **No HCC**<br>N = 582<sup>1</sup> | **HCC**<br>N = 31<sup>1</sup> | **Inconclusive**<br>N = 44<sup>1</sup> |
|---|---|---|---|---|
| **Age (years)** | 63 [56, 71] | 62 [56, 70] | 70 [65, 75] | 63 [50, 72] |
| **Sex, male** | 400 (61%) | 345 (59%) | 26 (84%) | 29 (66%) |
| **BMI (kg/m2)** | 30 [26, 35] | 30 [26, 35] | 33 [26, 37] | 29 [26, 34] |
| **Ethnicity** |  |  |  |  |
| White | 546 (83%) | 476 (82%) | 29 (94%) | 41 (93%) |
| Asian | 81 (12%) | 80 (14%) | 0 (0%) | 1 (2.3%) |
| Black | 8 (1.2%) | 7 (1.2%) | 0 (0%) | 1 (2.3%) |
| Other | 22 (3.3%) | 19 (3.3%) | 2 (6.5%) | 1 (2.3%) |
| **Deprivation (IMD decile)** | 2 [1, 5] | 3 [1, 6] | 2 [1, 4] | 3 [1, 4] |
| **Liver disease aetiology** |  |  |  |  |
| ALD | 242 (37%) | 213 (37%) | 6 (19%) | 23 (52%) |
| MASLD | 188 (29%) | 169 (29%) | 8 (26%) | 11 (25%) |
| HCV | 115 (18%) | 104 (18%) | 8 (26%) | 3 (6.8%) |
| MetALD | 65 (9.9%) | 55 (9.5%) | 7 (23%) | 3 (6.8%) |
| HBV | 14 (2.1%) | 12 (2.1%) | 0 (0%) | 2 (4.5%) |
| Autoimmune | 13 (2.0%) | 13 (2.2%) | 0 (0%) | 0 (0%) |
| Other | 20 (3.0%) | 16 (2.7%) | 2 (6.5%) | 2 (4.5%) |
| **Fibrosis stage (METAVIR/clinical)** |  |  |  |  |
| Cirrhosis (F4/clinical) | 598 (91%) | 527 (91%) | 30 (97%) | 41 (93%) |
| F3 | 56 (8.5%) | 52 (8.9%) | 1 (3.2%) | 3 (6.8%) |
| F1–2 | 3 (0.5%) | 3 (0.5%) | 0 (0%) | 0 (0%) |
| **Child-Pugh class (A:B:C), %** | 94:5:1 | 94:5:1 | 93:7:0 | 90:10:0 |
| **ECOG 0–1** | 541 (82%) | 481 (83%) | 23 (74%) | 37 (84%) |
| **EQ-5D-5L utility index<sup>2</sup>** | 0.79 [0.41, 0.94] | 0.80 [0.40, 0.94] | 0.67 [0.40, 0.96] | 0.82 [0.45, 0.96] |
| **EQ-5D-5L VAS** | 65 [50, 80] | 65 [50, 80] | 70 [45, 80] | 70 [50, 80] |
| **aMAP score** | 58 [52, 64] | 58 [52, 63] | 65 [59, 69] | 57 [51, 66] |
| (Missing) | 6 | 5 | 0 | 1 |
| **Time in surveillance (months)** | 25.3 [19.6, 28.1] | 25.8 [21.2, 28.4] | 10.6 [2.7, 16.9] | 19.7 [7.5, 25.0] |
| **Proportion of time covered (PTC)** |  |  |  |  |
| AFP/GAAD | 84.9 [68.2, 94.1] | 85.2 [69.2, 93.5] | 91.3 [67.2, 100.0] | 78.1 [55.0, 95.3] |
| Surveillance scan | 91.3 [79.1, 97.2] | 91.0 [80.2, 96.9] | 98.6 [90.7, 100.0] | 80.0 [54.6, 99.9] |
| All imaging | 94.8 [84.6, 98.8] | 94.7 [85.5, 98.5] | 99.1 [93.1, 100.0] | 90.9 [62.0, 100.0] |
| **BCLC stage, early/late** | – | – | 20 (65%) / 11 (35%) | – |
| **TNM stage, early/late** | – | – | 25 (81%) / 6 (19%) | – |

*<sup>1</sup>n (%); median (IQR). <sup>2</sup>EQ-5D-5L responses valued using the UK value set by Rowen et al.,<sup>20</sup> the NICE-recommended reference case. Lower IMD decile indicates greater deprivation. AFP, α-fetoprotein; ALD, alcohol-related liver disease; aMAP, age, male sex, albumin-bilirubin and platelets score; BCLC, Barcelona Clinic Liver Cancer; BMI, body mass index; ECOG, Eastern Cooperative Oncology Group performance status; EQ-5D-5L, EuroQol 5-dimension 5-level; GAAD, gender, age, AFP and des-γ-carboxy prothrombin (PIVKA-II) algorithm; HBV, hepatitis B virus; HCC, hepatocellular carcinoma; HCV, hepatitis C virus; IMD, Index of Multiple Deprivation; MASLD, metabolic dysfunction-associated steatotic liver disease; MetALD, MASLD with increased alcohol intake; METAVIR, fibrosis staging system; PTC, proportion of time covered; TNM, tumour, node, metastasis; VAS, visual analogue scale.*

Diagnostic performance of each strategy across overall, early (TNM), viral and non-viral strata is shown in Table 2 (contingency data, Table S3) and Figure S1. GAAD offered very good discrimination for HCC overall (AUC 0.87) and for early-stage disease (AUC 0.88; Figure 2). GAAD matched US on early-stage sensitivity (76% vs 74%), with no significant difference on paired comparison (p=0.399, Tables S4–S5 and Figure S2), though at lower specificity (81% vs 96%). Combined US+GAAD did not miss any early HCC (sensitivity 100%, specificity 77%), with a significant early-detection gain over US+AFP on paired comparison (+22%, 95% CI 6–44; p=0.011). US+AFP had comparable early-stage sensitivity to US alone (78% vs 74%, no difference on paired comparison, p=1.0), at similar specificity (95% vs 96%). All strategies significantly detected more early-stage disease than AFP alone (p<0.001) and performed better in viral than non-viral disease. In viral disease, GAAD matched US on both sensitivity (75% vs 75%) and specificity (97% vs 99%), with excellent discrimination (AUC 0.98). The sensitivity advantage of GAAD over US was greatest in non-viral disease (71% vs 59%), though at lower specificity (77% vs 95%). Combined US+GAAD reached 94–100% sensitivity across strata, with lower specificity.

**Figure 2:**
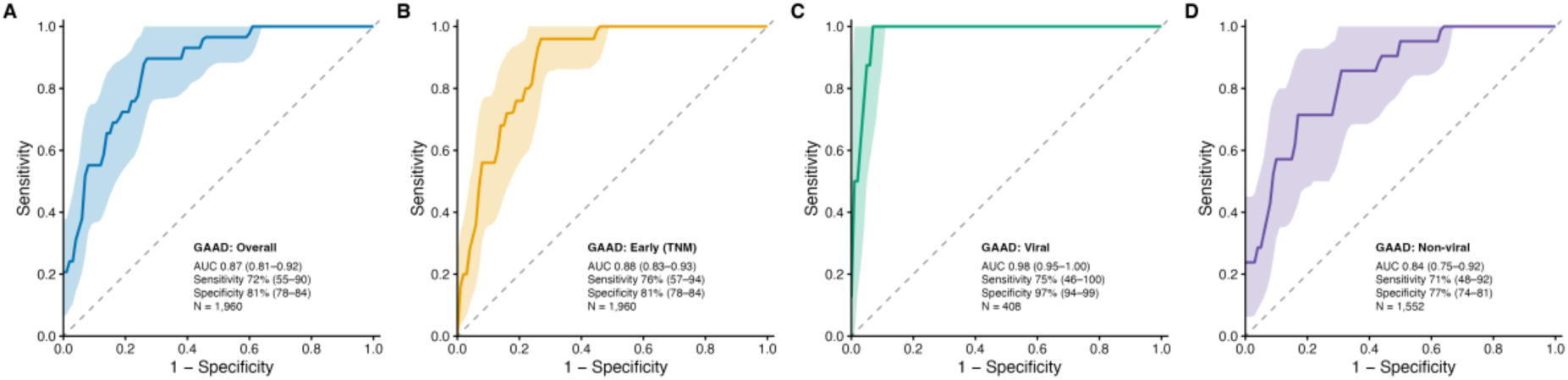
Diagnostic performance of GAAD for HCC detection within 6 months. ROC curves for GAAD are shown across strata – A: all HCC, B: early HCC (TNM stage; tumour burden), C: viral aetiology and D: non-viral aetiology. Curves plot sensitivity against 1 – specificity across all GAAD thresholds; the shaded band is the 95% confidence interval from a patient-clustered bootstrap (10,000 resamples). The AUC, sensitivity and specificity (each with 95% CI) at the ≥2.57 cut-off and the number of contributory tests are provided. The dashed diagonal denotes chance discrimination (AUC 0.50). AUC, area under the curve; CI, confidence interval; GAAD, gender, age, AFP and des-γ-carboxy prothrombin (PIVKA-II) algorithm; HCC, hepatocellular carcinoma; ROC, receiver operating characteristic; TNM, tumour node metastasis.

**Table 2:** Diagnostic accuracy of surveillance strategies for HCC detection across strata.

| **Stratum** | **Strategy** | **Sensitivity (%)** | **Specificity (%)** | **PPV (%)** | **NPV (%)** | **AUC** |
|---|---|---|---|---|---|---|
| **Overall** | AFP | 22.6 (8.7–38.5) | 99.2 (98.6–99.7) | 29.2 (11.8–54.2) | 98.8 (98.3–99.3) | 0.65 (0.54–0.75) |
|  | GAAD | 72.4 (54.5–89.5) | 81.3 (78.4–84.1) | 5.5 (3.3–8.1) | 99.5 (99.0–99.8) | 0.87 (0.81–0.92) |
|  | US | 64.0 (43.8–83.3) | 95.9 (94.9–96.8) | 16.2 (9.2–24.0) | 99.5 (99.2–99.8) | 0.80 (0.70–0.90) |
|  | US+AFP | 70.8 (52.2–88.0) | 94.5 (93.2–95.7) | 14.7 (8.4–21.5) | 99.6 (99.3–99.9) | 0.83 (0.73–0.91) |
|  | US+GAAD | 95.7 (85.7–100.0) | 77.1 (74.0–80.1) | 5.2 (3.2–7.5) | 99.9 (99.8–100.0) | 0.86 (0.81–0.90) |
| **Early (TNM)** | AFP | 20.0 (5.0–38.5) | 99.1 (98.5–99.6) | 20.8 (5.6–41.7) | 99.0 (98.5–99.5) | 0.63 (0.51–0.75) |
|  | GAAD | 76.0 (57.1–94.1) | 81.2 (78.4–84.0) | 5.0 (2.8–7.5) | 99.6 (99.2–99.9) | 0.88 (0.83–0.93) |
|  | US | 73.7 (52.4–92.9) | 95.8 (94.8–96.8) | 14.1 (7.6–21.6) | 99.7 (99.5–99.9) | 0.85 (0.74–0.95) |
|  | US+AFP | 77.8 (56.2–95.0) | 94.4 (93.1–95.6) | 12.1 (6.5–18.6) | 99.8 (99.5–99.9) | 0.86 (0.75–0.95) |
|  | US+GAAD | 100.0 (100.0–100.0) | 77.0 (73.9–80.0) | 4.5 (2.6–6.7) | 100.0 (100.0–100.0) | 0.88 (0.87–0.90) |
| **Viral** | AFP | 30.0 (0.0–60.0) | 100.0 (100.0–100.0) | 100.0 (100.0–100.0) | 98.3 (96.8–99.5) | 0.71 (0.51–0.88) |
|  | GAAD | 75.0 (46.2–100.0) | 96.8 (94.5–98.6) | 31.6 (11.8–54.5) | 99.5 (98.7–100.0) | 0.98 (0.95–1.00) |
|  | US | 75.0 (33.3–100.0) | 98.5 (97.2–99.5) | 50.0 (22.2–77.8) | 99.5 (98.4–100.0) | 0.87 (0.66–1.00) |
|  | US+AFP | 87.5 (66.7–100.0) | 98.3 (96.9–99.5) | 53.8 (27.3–80.0) | 99.7 (99.1–100.0) | 0.93 (0.83–1.00) |
|  | US+GAAD | 100.0 (100.0–100.0) | 95.1 (92.4–97.5) | 26.1 (9.1–45.8) | 100.0 (100.0–100.0) | 0.98 (0.96–0.99) |
| **Non-viral** | AFP | 19.0 (4.2–39.1) | 99.0 (98.2–99.6) | 19.0 (4.0–41.2) | 99.0 (98.3–99.5) | 0.62 (0.50–0.76) |
|  | GAAD | 71.4 (48.1–92.3) | 77.3 (73.8–80.6) | 4.1 (2.1–6.6) | 99.5 (99.0–99.9) | 0.84 (0.75–0.92) |
|  | US | 58.8 (33.3–82.6) | 95.2 (94.0–96.4) | 11.5 (5.1–19.0) | 99.5 (99.2–99.9) | 0.77 (0.64–0.89) |
|  | US+AFP | 62.5 (37.5–85.7) | 93.6 (92.0–95.0) | 9.7 (4.2–16.2) | 99.6 (99.2–99.9) | 0.78 (0.65–0.90) |
|  | US+GAAD | 94.1 (80.0–100.0) | 72.6 (68.9–76.2) | 4.0 (2.2–6.1) | 99.9 (99.7–100.0) | 0.83 (0.76–0.88) |

*Diagnostic accuracy estimates are provided with 95% confidence intervals from a patient-clustered bootstrap (10,000 resamples). AUC is the area across all thresholds for the continuous tests (AFP, GAAD) and a single operating-point value, (sensitivity + specificity)/2, for the binary strategies (US, US+AFP, US+GAAD). Early (TNM), stage I–II (T1a–T2, N0M0). AFP, α-fetoprotein; AUC, area under the receiver operating characteristic curve; GAAD, gender, age, AFP and des-γ-carboxy prothrombin (PIVKA-II) algorithm; HCC, hepatocellular carcinoma; NPV, negative predictive value; PPV, positive predictive value; TNM, tumour node metastasis; US, ultrasound.*

The impact of GAAD on false-positive rates was a key outcome measure. False-positive rates for AFP, US, US+AFP, GAAD and US+GAAD were 0.8%, 4.1%, 5.5%, 18.7% and 22.9% respectively (Figure 3, Table S6). Surveillance strategies including GAAD significantly increased false-positive rates compared with routine care (US±AFP; p<0.001 across paired comparisons, Table S7 and Figure S2). Overall, 436 (22%) of GAAD tests were positive and triggered confirmatory imaging (Table S8). Of participants, 201 (31%) had a positive GAAD within follow-up (Table S9), 154 (23%) on GAAD alone (with negative US and AFP).

**Figure 3:**
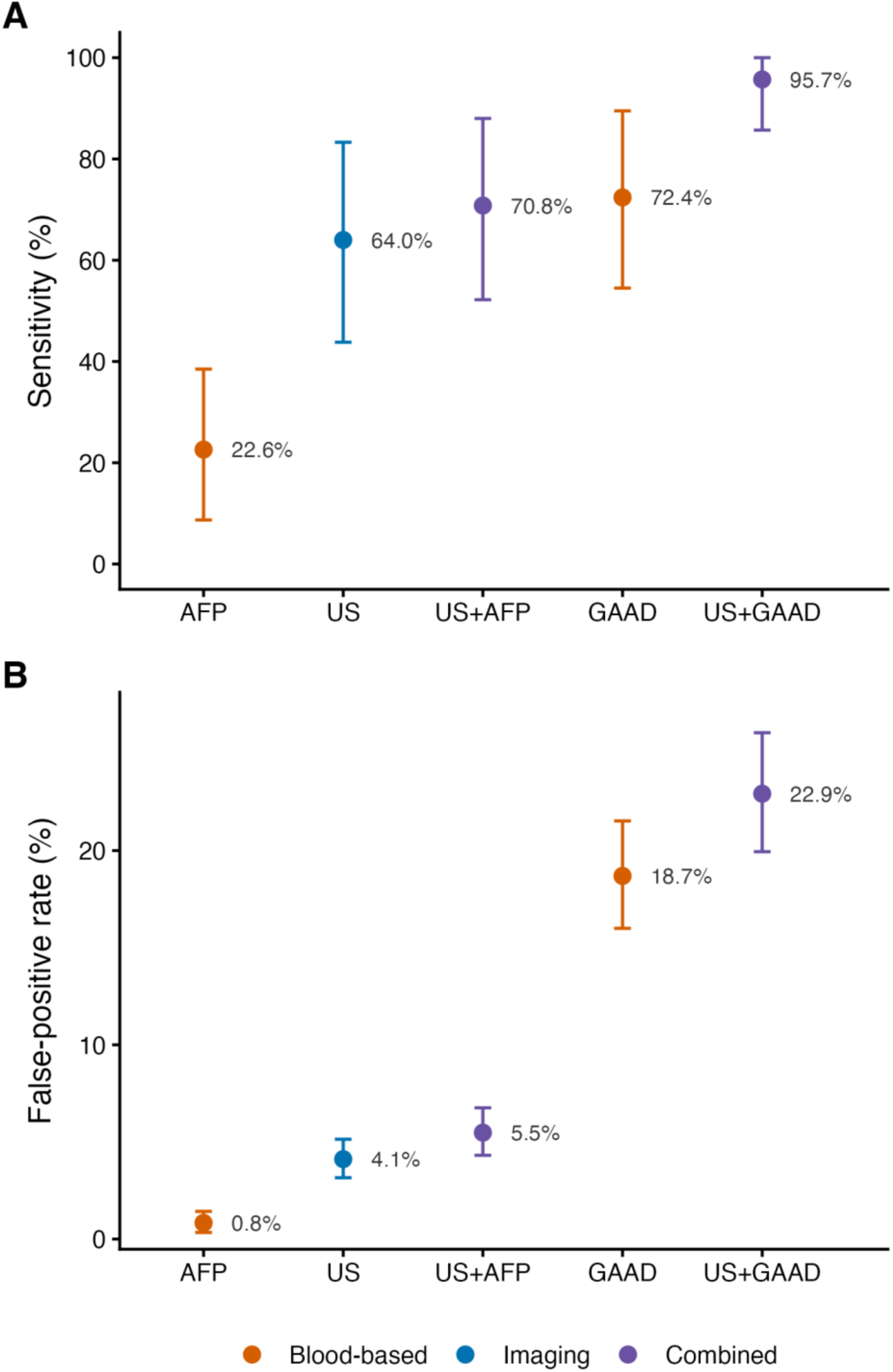
Sensitivity and false-positive rate by surveillance strategy. Points are: (A) overall sensitivity (proportion positive among tests where HCC occurred within 6 months) and (B) false-positive rate (proportion positive among tests where HCC did not occur within 6 months; equivalently 1 – specificity), counted per surveillance test, for the five strategies (AFP, US, US+AFP, GAAD, US+GAAD); whiskers are 95% confidence intervals from a patient-clustered bootstrap (10,000 resamples). Strategies are grouped by modality (blood-based, imaging and combination). AFP, α-fetoprotein; GAAD, gender, age, AFP and des-γ-carboxy prothrombin (PIVKA-II) algorithm; HCC, hepatocellular carcinoma; US, ultrasound.

Secondary analyses were conducted to further explore GAAD utility. Among patients classified as no HCC, higher peak GAAD was independently associated with baseline Child-Pugh score (standardised β 0.63, 95% CI 0.46–0.79), non-viral aetiology (0.58, 0.19–0.96), Charlson Comorbidity Index (0.44, 0.28–0.60), lower platelet count (0.38, 0.22–0.54) and alcohol consumption (0.33, 0.17–0.48); no association was identified with active cancer, creatinine or BMI (Figure 4, Figure S3). Overall, 24% of positive GAAD results led to a change in management after confirmatory imaging, with several active pathologies observed (Figure S4). Analyses of GAAD-positivity by age and sex, of GAAD-negative HCC cases, and of GAAD/AFP discordance are provided (Figure S5, Tables S11–S12).

**Figure 4:**
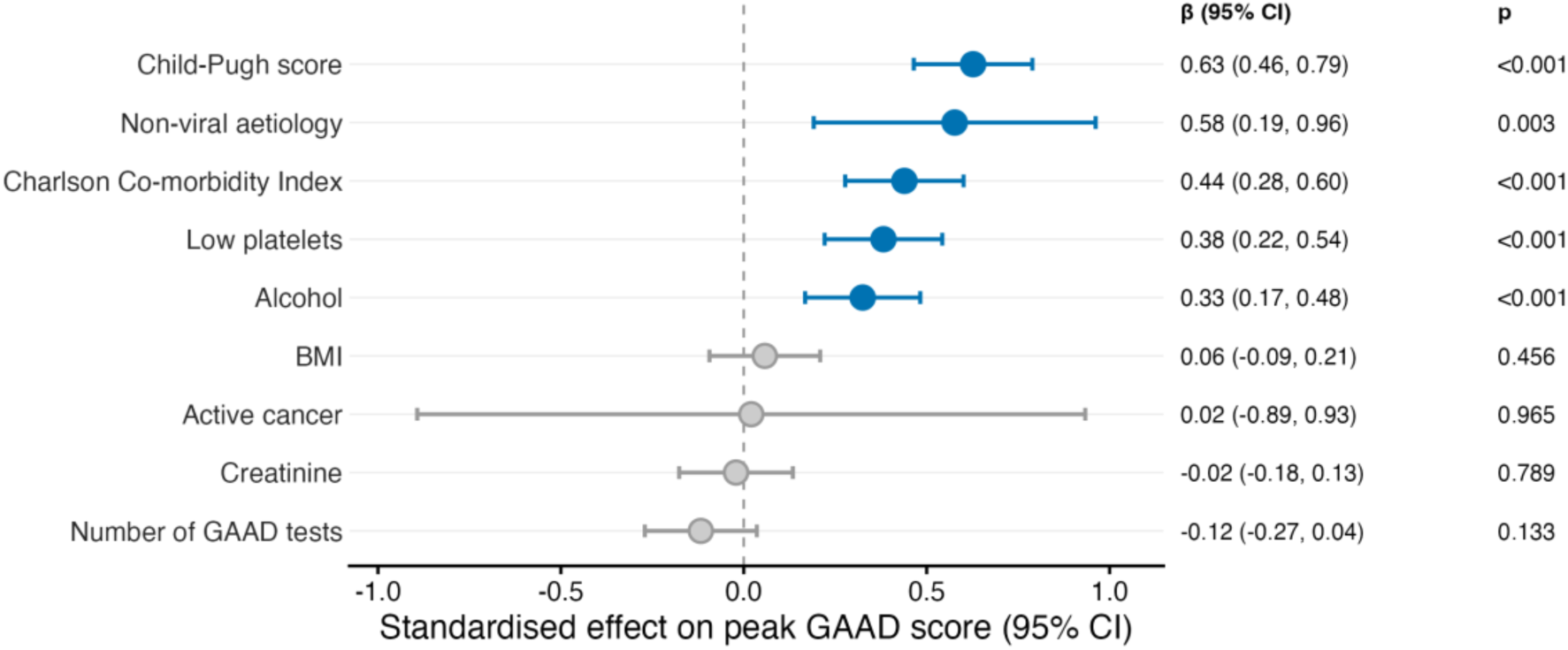
Independent baseline associations with GAAD elevation in the absence of HCC. The analysis was restricted to patients in the no HCC group who underwent GAAD testing; the outcome was each patient’s peak GAAD score across follow-up. The forest plot shows standardised effects (per 1 SD for continuous predictors) from a single multivariable linear model, with 95% CIs. Continuous predictors were Child-Pugh score, alcohol, creatinine, BMI, low platelets (a portal-hypertension proxy; sign reversed so the effect reads per lower count), Charlson Comorbidity Index and number of GAAD tests; the binary factors were active cancer and non-viral versus viral aetiology (category contrast). The aligned right-hand column lists the standardised β (95% CI) and p value for each predictor. Points right of the dashed zero line indicate higher peak GAAD. The active-cancer estimate has a wide interval, reflecting the small number affected. Age and sex were excluded as components of the GAAD algorithm. As a secondary analysis, findings are hypothesis-generating and p values were not adjusted for multiple comparisons. AFP, α-fetoprotein; BMI, body mass index; CI, confidence interval; GAAD, gender, age, AFP and des-γ-carboxy prothrombin (PIVKA-II) algorithm; HCC, hepatocellular carcinoma; SD, standard deviation.

GAAD provided the earliest signal of HCC (Figure 5), with a median lead-time to diagnosis of 2.1 months (IQR 1.1–9.0), compared with 1.6 months (1.0–3.9) for US and 1.0 months (0.5–1.6) for AFP (Table S13, Figures S6–S7). Of the 31 HCC cases, 8 (26%) were detected by GAAD but missed by US+AFP, with 4 allocated curative treatment and 1 chemoembolisation (Table S14).

**Figure 5:**
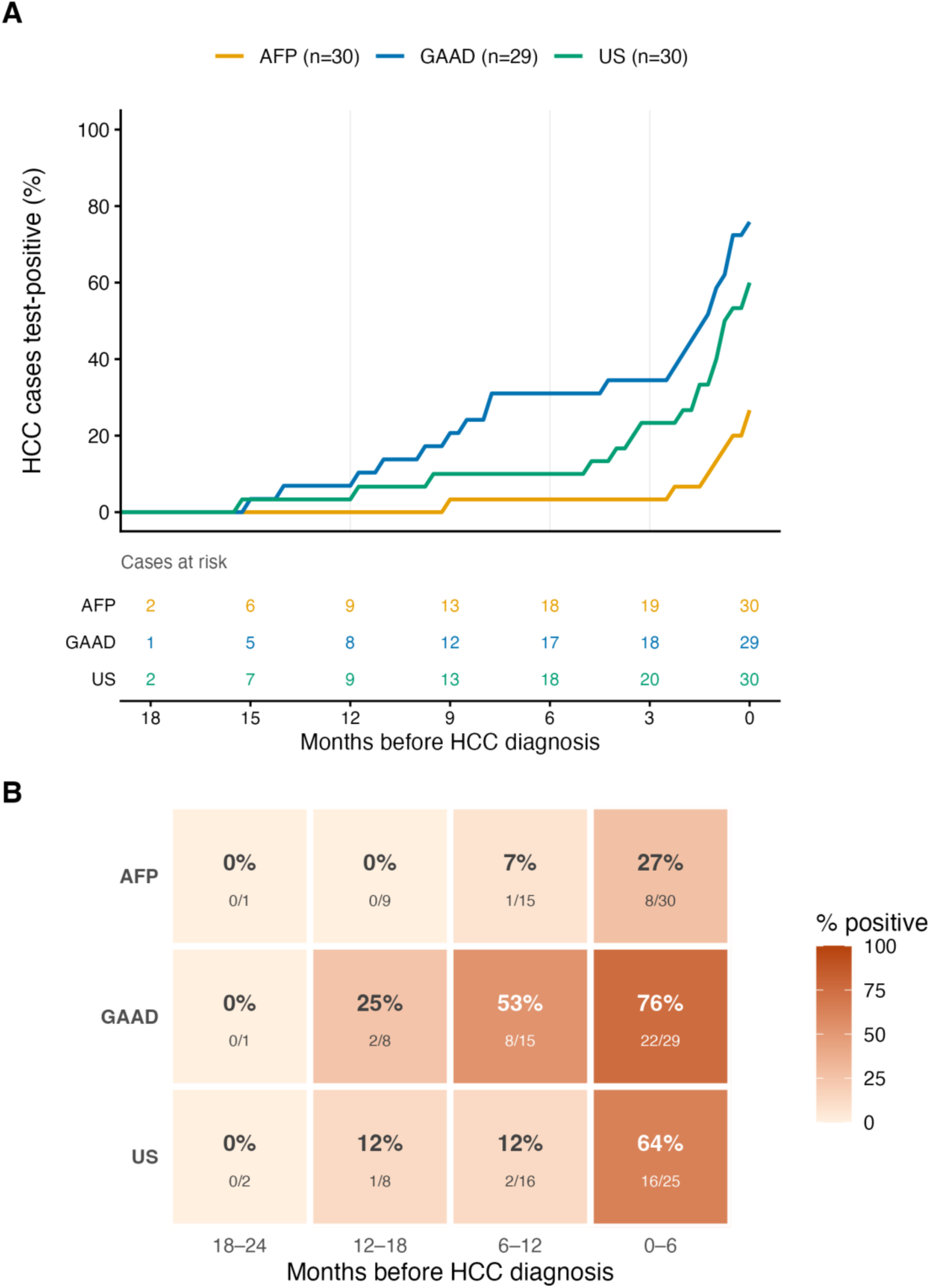
Lead-time from first positive surveillance test to HCC diagnosis. Both panels are restricted to the 31 patients who developed HCC and time runs towards diagnosis on the right. A: Cumulative percentage testing positive by a given time before diagnosis for each test (AFP, GAAD, US), with the number of cases still under surveillance (at risk) for each test shown in the strip beneath; the denominator is the cases in whom that test was performed (n in the legend). B: Heatmap showing proportion with a positive test by test and lead-time window (18–24, 12–18, 6–12, 0–6 months before diagnosis); each cell shows the percentage (positives / tested); a case tested more than once within a window counts once. As a secondary analysis, curves and cells are descriptive with no confidence intervals. AFP, α-fetoprotein; GAAD, gender, age, AFP and des-γ-carboxy prothrombin (PIVKA-II) algorithm; HCC, hepatocellular carcinoma; US, ultrasound.

Surveillance quality was measured in terms of adherence, test synchronisation and outcomes. Across 2,353 surveillance episodes, 2,112 blood tests, 2,196 surveillance scans and 484 confirmatory scans were completed (Table S8). Median intervals between paired tests were 0 days (IQR 0–28) for blood and US, 37 days (21–65) for US and confirmatory MR/CT, and 35 days (22–56) for blood and confirmatory MR/CT (Table S10). Adherence to 6-monthly testing was high, with an overall PTC of 79% for AFP/GAAD and 85% for surveillance imaging, rising to 88% when considering surveillance and confirmatory imaging together (Figure 6, Table S9). At 2 years, 31 (4.7%) had developed HCC, 5.3% had discontinued and 5.5% had died (2.85 per 100 patient-years, 95% CI 2.00–3.95), with 85% remaining engaged in surveillance.

**Figure 6:**
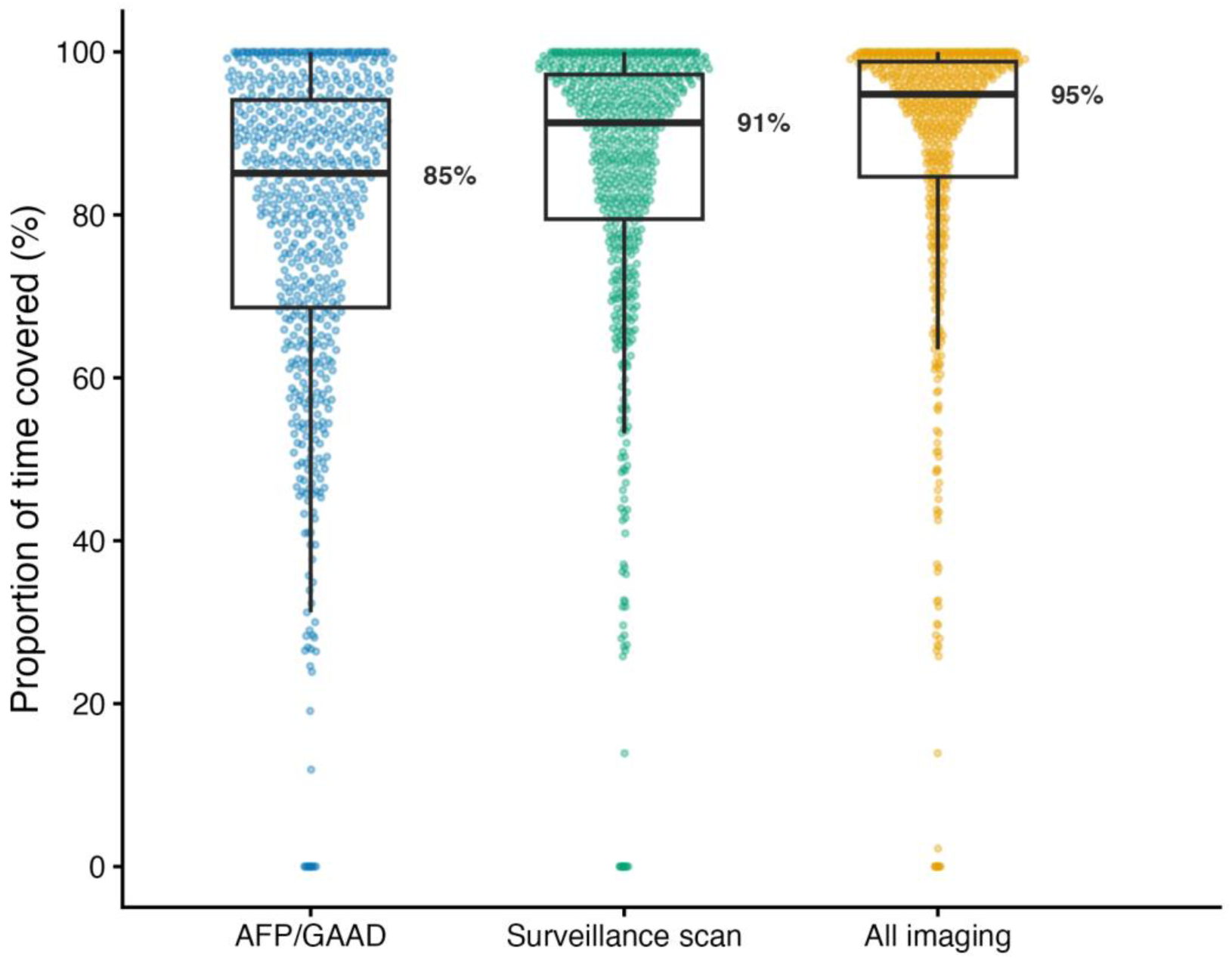
Surveillance adherence across test categories. Proportion of time covered (PTC) is a longitudinal measure of adherence that accounts for test timing, calculated as the time covered (assuming 6 months of cover per test) divided by the surveillance period (the earlier of first test or enrolment + 6 months, to the first of HCC, death, discontinuation or study end). PTC was calculated across test categories including surveillance blood tests (AFP/GAAD), surveillance scans (any modality) and all imaging (cumulative of surveillance and confirmatory imaging of any modality). Each point is one patient; boxes show the median and interquartile range with whiskers to 1.5×IQR, and the labelled value is the median PTC. Adherence was high across test categories, supporting the robustness of test-performance analyses. AFP, α-fetoprotein; GAAD, gender, age, AFP and des-γ-carboxy prothrombin (PIVKA-II) algorithm; HCC, hepatocellular carcinoma; IQR, interquartile range; PTC, proportion of time covered.

Risk stratification was explored post-hoc using aMAP. The median score at baseline was 58 (IQR 52–64), with most patients classified as high (≥60, 44%) or medium risk (50–60, 39%) and fewer low risk (<50, 17%). Baseline aMAP effectively stratified HCC incidence, accounting for death as a competing risk: 24-month cumulative incidence was 8.2% in the high-risk group (95% CI 5.3–11.9, 22 events) and 2.8% in the medium-risk group (95% CI 1.3–5.5, 7 events), with no events in the low-risk group (p=0.001; Figure S8).

## Discussion

In this phase 4 real-world diagnostic accuracy study, we prospectively evaluated GAAD in 657 patients with cirrhosis or at-risk HBV undergoing HCC surveillance in a representative, mixed-aetiology population not enriched for HCC. GAAD demonstrated very good discrimination for HCC and matched US on early-stage sensitivity. This came at a significantly higher false-positive rate. Combined US+GAAD missed no early-stage disease and was significantly more sensitive than routine care, supporting its role as an adjunct that could widen access to curative treatment. Diagnostic performance across strategies was lower in non-viral disease (80% of the cohort), although the sensitivity advantage of GAAD over US was greatest in this group, an increasingly relevant population as the global burden of steatotic liver disease rises.^2,11^

The performance of GAAD in this prospective real-world setting was consistent with the current evidence base, mostly case-control (phase 2) studies in Asian populations with viral-disease predominance.^16,17^ Early-stage sensitivity was comparable to pooled estimates at the 2.57 cut-off (76% [95% CI 57–94] vs 68% [63–73]), while specificity was lower (81% [78– 84] vs 93% [82–97]), though pooled estimates were derived from few studies.^17^ For HCC within 6 months, the overall AUC of 0.87 (0.81–0.92) was higher than 0.80 (0.73–0.87) reported by Marsh et al. in a phase 3 retrospective blinded evaluation in a mixed-aetiology population,^14^ but below 0.91 (0.89–0.94) in the initial case-control study.^16^ Beyond validation as a standalone test, we provide the first evaluation of GAAD as an adjunct. Combined US+GAAD had significantly higher early-stage sensitivity than US+AFP and detected early cancers missed by routine surveillance, within the window for curative treatment.

This early-detection gain came at the cost of a fourfold higher false-positive rate than US+AFP. Nearly a third of participants had a positive GAAD during surveillance, increasing the testing burden on patients and demand for MR imaging. Among patients without HCC, GAAD elevation was independently associated with baseline hepatic dysfunction, comorbidity and alcohol use. The inclusion of age and sex in the algorithm shaped GAAD positivity. Older men were frequently positive despite low AFP and PIVKA-II, introducing a tension between HCC risk and the diminishing benefit of surveillance in older adults.^5^ Conversely, two of the GAAD-negative HCC cases were women with PIVKA-II elevation. GAAD remained negative despite raised AFP in eight patients under 65, none diagnosed with HCC during follow-up. Together, these observations emphasise that GAAD results require interpretation within the broader clinical context.^16^

US and GAAD can be complementary technologies to improve outcomes in HCC. US alone performed well in early-stage disease (sensitivity 74%, specificity 96%, AUC 0.85), exceeding historical reports^10^ and consistent with Hirode et al.^27^ – reinforcing the value of high-quality US surveillance. However, this was achieved in a large tertiary centre with specialist ultrasonographers and advanced equipment. Replicating it across a spectrum of services and low-resource settings will be challenging, owing to operator dependence and variable pathway quality. Conversely, blood-based strategies like GAAD are more readily standardised (assuming robust laboratory integration) and could widen coverage where radiology access is limited.^13^ Blood-based surveillance can be undertaken outside of traditional healthcare settings, improving access to underserved communities and shifting care closer to where patients live. Together, imaging and blood-based strategies could broaden access and detect more treatable HCC.

We achieved high adherence to 6-monthly testing (79% coverage by blood tests and 85% by surveillance imaging). The marginally lower blood-test adherence reflected familiarity with prior US surveillance and the need for additional bloods synchronised with scans. These adherence rates far exceed the 24–52% reported in international meta-analyses^28^ and our previous retrospective evaluation of this surveillance pathway (17% AFP, 56% imaging).^25^ This high bar reflected the prospective design and informed engagement: enhanced communication, a consistent clinical team and setting, and an interventional pathway with navigation and reminders. Curative treatment was allocated in 71% of HCC cases and received by 63%, a stepwise improvement on receipt benchmarks within this surveillance pathway (54%)^25^ and for all HCC nationally (21%).^29^ Our findings illustrate the potential benefit of a high-quality surveillance pathway.

Risk-based surveillance has the potential to improve efficiency and outcomes.^6,11^ Given the GAAD algorithm incorporates age and sex, one could argue it behaves as a risk-stratification rather than a diagnostic tool. aMAP, the most widely validated aetiology-agnostic risk score, effectively stratified HCC incidence with no events in the low-risk group, providing further validation in a contemporary aetiology mix.^26,30^ Whether low-risk patients could be removed from surveillance or assigned a less intensive testing strategy is a pertinent question that requires investigation. Doing so safely would spare unnecessary testing and concentrate resources where risk and potential benefit are greatest.

Our study has several strengths. To our knowledge, this is the first prospective real-world validation of GAAD, and the first to evaluate its performance as an adjunct to US. Testing was 6-monthly alongside routine care (US±AFP), comparing strategies within participants to limit confounding and enable direct assessment of agreement and discordance. Any positive test triggered confirmatory imaging, providing a synchronised reference standard. High adherence minimised missing test data and increased the internal validity of our diagnostic accuracy estimates. In contrast to the existing evidence base, the study population was predominantly ALD (37%) and MASLD (29%), offering an important evaluation of GAAD in a contemporary aetiology mix. In addition, measures were taken to increase research access for underserved groups, aligning with principles of real-world evidence generation.^19^ The resulting cohort was representative of typical Western surveillance populations, with growing relevance worldwide as steatotic liver disease rises.

There are limitations to consider. As a pragmatic implementation study, it was not powered for the primary surveillance outcome (HCC), as the low cancer conversion rate in cirrhosis (1–3%) and relatively short follow-up would have required an unachievable sample size. The cohort was drawn from a single geographical region, so these findings require validation in other settings. Early detection was not assessed against clinical endpoints. Serial health-related quality-of-life data were not collected, limiting quantification of the psychological impact of false positives. Test sensitivity should be considered exploratory given the few events and potential underestimation of false negatives, as patients with a negative final surveillance episode did not undergo the reference standard at study end. However, this applied equally across strategies, preserving comparisons and, with a known low event rate, is unlikely to substantially misrepresent performance.

## Conclusions

Improving the sensitivity and coverage of surveillance is central to better HCC outcomes.^11^ GAAD is a technology that can offer blood-based surveillance in groups where US visualisation is sub-optimal or radiology access is limited. It matched current strategies on early-stage sensitivity and provided early-detection gains as an adjunct to US, though at higher false-positive rates. Definitive trials and further real-world evidence are needed to establish the impact on survival, quality of life and cost-effectiveness. If borne out, a scalable blood-based strategy could extend coverage to underserved populations and move surveillance beyond one-size-fits-all pathways towards a more personalised approach.

## Abbreviations

AFP: a-fetoprotein
AFP-L3: lens culinaris agglutinin-reactive AFP
ALD: alcohol-related liver disease
aMAP: age–male sex–albumin-bilirubin–platelets HCC risk score
BCLC: Barcelona Clinic Liver Cancer
BMI: body mass index
CT: computed tomography
ECOG: Eastern Cooperative Oncology Group
EQ-5D-5L: EuroQol 5-dimension 5-level
GAAD: gender, age, AFP and des-γ-carboxy prothrombin (PIVKA-II)
GALAD: gender, age, AFP-L3, AFP and des-γ-carboxy prothrombin (PIVKA-II)
HBV: hepatitis B virus
HCC: hepatocellular carcinoma
HCV: cured hepatitis C virus
HPB: hepatopancreatobiliary
IMD: Index of Multiple Deprivation
LI-RADS: Liver Imaging Reporting and Data System
MASLD: metabolic dysfunction-associated steatotic liver disease
MDT: multidisciplinary team
METAVIR: fibrosis staging system
MRI: magnetic resonance imaging
PIVKA-II: protein induced by vitamin K absence or antagonist-II
PTC: proportion of time covered
SABR: stereotactic ablative radiotherapy
STARD: Standards for Reporting of Diagnostic Accuracy Studies
TNM: tumour, node, metastasis
US: ultrasound
VAS: visual analogue scale

## Acknowledgements

This study was funded by the NHS England Cancer Programme (NCPC02013), supported by Small Business Research Initiative (SBRI) Healthcare and sponsored by Manchester University NHS Foundation Trust (B01938). Roche Diagnostics provided in-kind support with GAAD integration and assay consumables. We are grateful to NHS England and SBRI Healthcare for oversight and to Unity Insights for their independent evaluation, ensuring this real-world research was conducted to a high standard. We thank all the participants and clinical hepatology teams for their support. We appreciate the valuable contributions from our patient and public representatives who helped to shape the study design and patient-facing materials. We thank the REVISE HCC Consortium: Manchester University NHS Foundation Trust, University of Manchester, Imperial College London, Unity Insights, Roche Diagnostics, Health Innovation Manchester, Greater Manchester Cancer Alliance, Vocal and Liver UK. The views expressed are those of the authors and not necessarily those of NHS England or the Department of Health and Social Care.

## Authors contributions

VSA, KPH, NAH and AJA obtained funding. VSA, KPH, NAH and CM designed the study. OS was the project manager. SR was a patient advisor throughout the research process. HP and EJ supported study set-up. AJA supported GAAD integration. CM, KS, SL and KK collected data and provided clinical care to participants. JN was the Pathway Navigator. VSA and MIP had clinical oversight. AR, CM and VSA analysed and interpreted the data. CM and VSA drafted and edited the manuscript. CM, AR and VSA accessed and verified the underlying data; all authors had access to the data. All authors reviewed and approved the final manuscript. The corresponding author had final responsibility for the decision to submit for publication.

## Data availability

The study protocol is provided (https://doi.org/10.48420/33139880). Subject to approval by the corresponding author and with an appropriate data sharing agreement, anonymised study data and a data dictionary can be made available following publication for future ethically approved research. Requests should be directed to Varinder S Athwal.

## Clinical trial number

NCT05971108

## Supplementary material

### Methods S1: Diagnostic accuracy analysis

Diagnostic accuracy is reported following STARD guidance.^1^ Five surveillance strategies were compared: AFP, GAAD, US, US+AFP and US+GAAD. For combinations, a result was positive if either component was positive, and negative only if both components were negative. Each index test was classified against the reference standard for the target condition (HCC), ascertained within 6 months of the test. Where confirmatory imaging was absent, no HCC was assumed if follow-up was ≥6 months and surveillance tests including US were negative. Surveillance tests were excluded from diagnostic accuracy analyses where HCC status was inconclusive: intermediate (US-2/LR-3) or uncategorisable (LR-NC) imaging, a positive surveillance test without confirmatory imaging, or inadequate follow-up (<6 months and no MR/CT). Sensitivity, specificity, positive predictive value (PPV), negative predictive value (NPV) and area under the receiver operating characteristic curve (AUC) were calculated for each index test and paired combination. AUC was calculated across all thresholds for continuous tests (AFP, GAAD), and as a single operating point ([sensitivity + specificity]/2) for binary tests (US and combinations). A patient-clustered bootstrap (10,000 resamples) calculated 95% confidence intervals (CIs) for all diagnostic accuracy estimates and two-sided p values for paired comparisons of sensitivity and false-positive rate (1 − specificity) between strategies. This accounted for correlation between repeated surveillance episodes within patients, without conditioning on the number of HCC and no-HCC episodes. Comparisons used surveillance episodes where both strategies were evaluable, and p values were obtained by inverting the bootstrap CI of the difference (twice the smaller tail probability, with mid-p handling of ties), without adjusting for multiplicity.

### Methods S2: Proportion of time covered (PTC)

Surveillance adherence was assessed using proportion of time covered (PTC), a longitudinal measure accounting for test timing.^2,3^ The follow-up period was the time between study enrolment and the first of HCC, death, discontinuation or study end. Given prior test coverage at enrolment was unknown, the surveillance period used corrected start dates (the earlier of the first test or enrolment + 6 months).^3^ PTC was the time covered (assuming 6 months of cover per test) divided by the surveillance period. Overall PTC was the sum of time covered divided by the sum of the surveillance period across a group, providing a time-weighted population average.

**Table S1:** Representation from underserved groups.

| **Group** | **N (%)** |
|---|---|
| Alcohol use disorder<sup>1</sup> | 326 (49.6) |
| Substance misuse / addiction<sup>1</sup> | 65 (9.9) |
| Non-English speaker (translator required) | 35 (5.3) |
| Military veteran | 20 (3.0) |
| In criminal justice system | 9 (1.4) |
| No fixed abode / homeless | 5 (0.8) |
| Refugees / asylum seekers | 0 (0.0) |
| Any of the above<sup>2</sup> | 392 (59.7) |

*Values are n (%) of 657 enrolled patients.*
*<sup>1</sup>Either active or previous history. <sup>2</sup>A patient may belong to more than one group, so the individual groups do not sum to 'Any of the above'.*

**Table S2:**
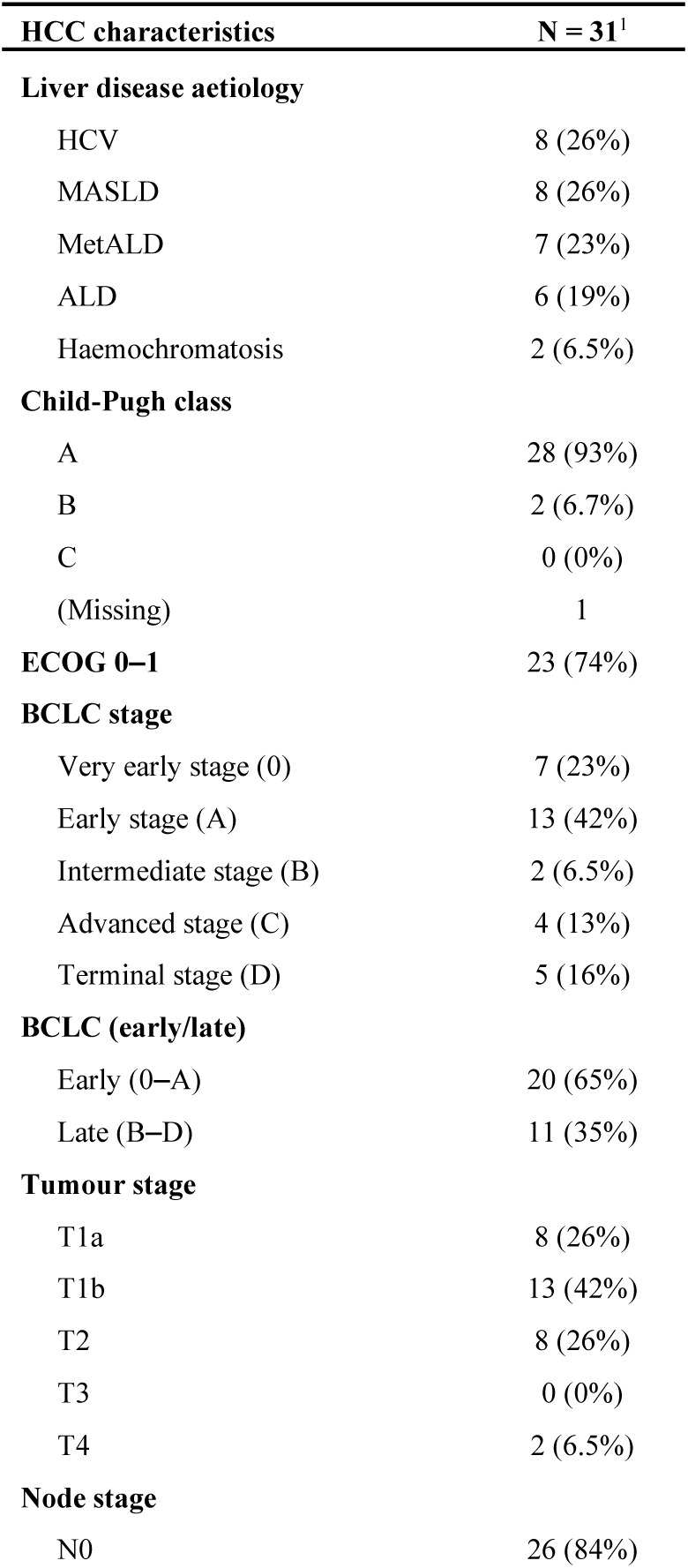
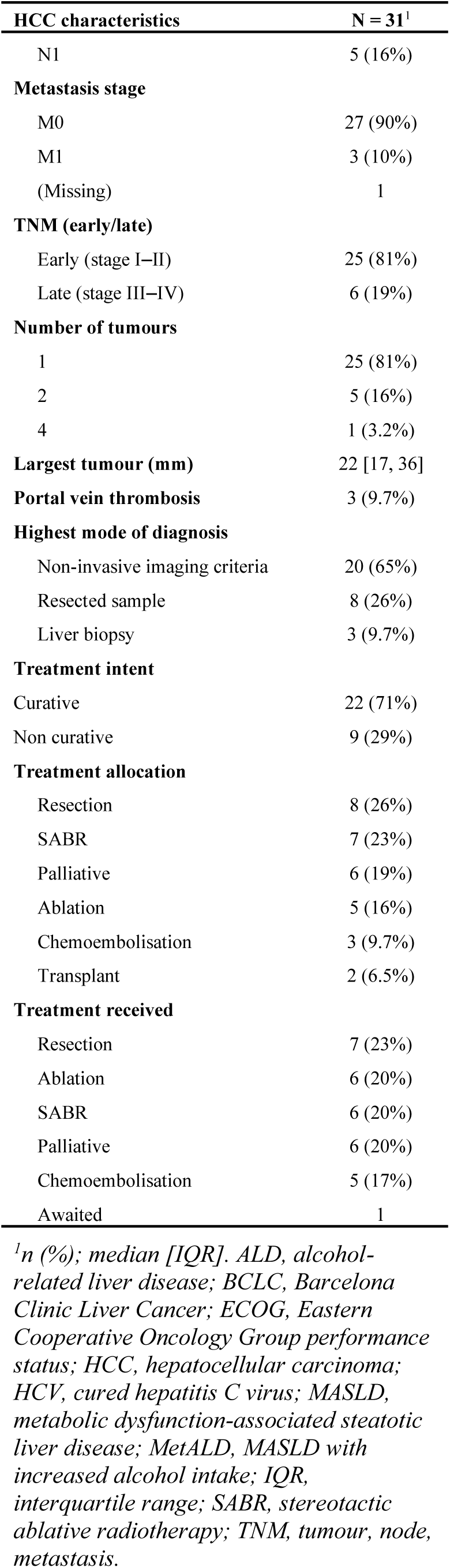
HCC characteristics.

| **HCC characteristics** | **N = 31**<sup>1</sup> |
|---|---|
| **Liver disease aetiology** |  |
| HCV | 8 (26%) |
| MASLD | 8 (26%) |
| MetALD | 7 (23%) |
| ALD | 6 (19%) |
| Haemochromatosis | 2 (6.5%) |
| **Child-Pugh class** |  |
| A | 28 (93%) |
| B | 2 (6.7%) |
| C | 0 (0%) |
| (Missing) | 1 |
| **ECOG 0–1** | 23 (74%) |
| **BCLC stage** |  |
| Very early stage (0) | 7 (23%) |
| Early stage (A) | 13 (42%) |
| Intermediate stage (B) | 2 (6.5%) |
| Advanced stage (C) | 4 (13%) |
| Terminal stage (D) | 5 (16%) |
| **BCLC (early/late)** |  |
| Early (0–A) | 20 (65%) |
| Late (B–D) | 11 (35%) |
| **Tumour stage** |  |
| T1a | 8 (26%) |
| T1b | 13 (42%) |
| T2 | 8 (26%) |
| T3 | 0 (0%) |
| T4 | 2 (6.5%) |
| **Node stage** |  |
| N0 | 26 (84%) |
| **HCC characteristics** | **N = 31**<sup>1</sup> |
| N1 | 5 (16%) |
| **Metastasis stage** |  |
| M0 | 27 (90%) |
| M1 | 3 (10%) |
| (Missing) | 1 |
| **TNM (early/late)** |  |
| Early (stage I–II) | 25 (81%) |
| Late (stage III–IV) | 6 (19%) |
| **Number of tumours** |  |
| 1 | 25 (81%) |
| 2 | 5 (16%) |
| 4 | 1 (3.2%) |
| **Largest tumour (mm)** | 22 [17, 36] |
| **Portal vein thrombosis** | 3 (9.7%) |
| **Highest mode of diagnosis** |  |
| Non-invasive imaging criteria | 20 (65%) |
| Resected sample | 8 (26%) |
| Liver biopsy | 3 (9.7%) |
| **Treatment intent** |  |
| Curative | 22 (71%) |
| Non curative | 9 (29%) |
| **Treatment allocation** |  |
| Resection | 8 (26%) |
| SABR | 7 (23%) |
| Palliative | 6 (19%) |
| Ablation | 5 (16%) |
| Chemoembolisation | 3 (9.7%) |
| Transplant | 2 (6.5%) |
| **Treatment received** |  |
| Resection | 7 (23%) |
| Ablation | 6 (20%) |
| SABR | 6 (20%) |
| Palliative | 6 (20%) |
| Chemoembolisation | 5 (17%) |
| Awaited | 1 |

*<sup>1</sup>n (%); median [IQR]. ALD, alcohol-related liver disease; BCLC, Barcelona Clinic Liver Cancer; ECOG, Eastern Cooperative Oncology Group performance status; HCC, hepatocellular carcinoma; HCV, cured hepatitis C virus; MASLD, metabolic dysfunction-associated steatotic liver disease; MetALD, MASLD with increased alcohol intake; IQR, interquartile range; SABR, stereotactic ablative radiotherapy; TNM, tumour, node, metastasis.*

**Table S3:** Contingency table of diagnostic performance for HCC within 6 months.

| **Strategy** | **True positive** | **False positive** | **False negative** | **True negative** | **Total tested** |
|---|---|---|---|---|---|
| AFP | 7 | 17 | 24 | 2,025 | 2,073 |
| GAAD | 21 | 361 | 8 | 1,570 | 1,960 |
| US | 16 | 83 | 9 | 1,934 | 2,042 |
| US+AFP | 17 | 99 | 7 | 1,708 | 1,831 |
| US+GAAD | 22 | 401 | 1 | 1,348 | 1,772 |

*Counts are index tests classified against the reference standard for the target condition (HCC), ascertained within the 6-month window. Tests were excluded where HCC status was inconclusive (Methods S1). AFP, α-fetoprotein; GAAD, gender, age, AFP and des-γ-carboxy prothrombin (PIVKA-II) algorithm; HCC, hepatocellular carcinoma; US, ultrasound.*

**Figure S1:**
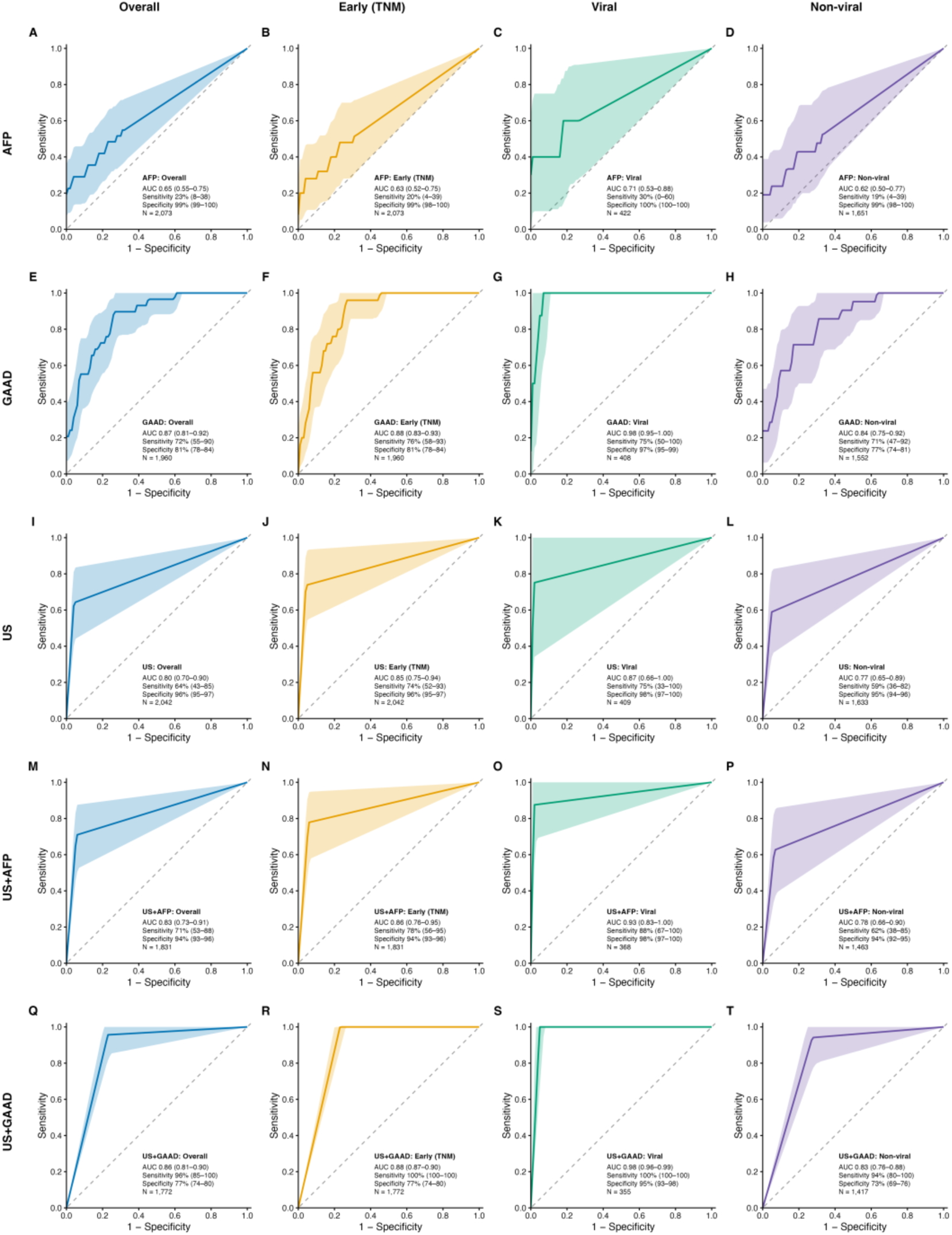
Diagnostic performance for HCC within 6 months by strategy and strata. ROC curves are arranged in a five-by-four grid, one row per strategy and one column per stratum (overall, early-stage [TNM], viral and non-viral). Curves plot sensitivity against 1 − specificity; the shaded band is the 95% CI from a patient-clustered bootstrap (1000 resamples). Each panel is labelled with the strategy and stratum, and annotated with the AUC, sensitivity and specificity (each with 95% CI) and the number of evaluable tests (N). Test positivity was defined at the operating point (GAAD ≥2.57, manufacturer-recommended; AFP ≥10 kU/L [12.1 ng/mL], UK clinical cut-off). For binary strategies (US and combinations) the ROC reduces to a single operating point, so the AUC is the trapezoidal area, (sensitivity + specificity)/2, rather than a measure of threshold-independent discrimination. The dashed diagonal denotes chance discrimination (AUC 0.50). AFP, α-fetoprotein; AUC, area under the ROC curve; CI, confidence interval; GAAD, gender, age, AFP and des-γ-carboxy prothrombin (PIVKA-II) algorithm; HCC, hepatocellular carcinoma; ROC, receiver operating characteristic; TNM, tumour, node, metastasis; US, ultrasound.

**Table S4:** Paired comparison of overall sensitivity between surveillance strategies.

| **Comparison** | **Patients (N)** | **Paired episodes (n)** | **Overall sensitivity, first (%)** | **Overall sensitivity, second (%)** | **Difference (%)** | **p** |
|---|---|---|---|---|---|---|
| US+GAAD vs GAAD | 21 | 21 | 95.2 | 81.0 | 14.3 (0.0, 28.6) | 0.046 |
| US+GAAD vs US+AFP | 22 | 22 | 95.5 | 72.7 | 22.7 (4.5, 40.9) | 0.004 |
| US+GAAD vs US | 22 | 22 | 95.5 | 72.7 | 22.7 (4.5, 40.9) | 0.004 |
| US+GAAD vs AFP | 21 | 21 | 95.2 | 23.8 | 71.4 (52.4, 90.5) | <0.001 |
| GAAD vs US+AFP | 20 | 20 | 80.0 | 70.0 | 10.0 (-15.0, 35.0) | 0.489 |
| GAAD vs US | 20 | 20 | 80.0 | 70.0 | 10.0 (-15.0, 35.0) | 0.475 |
| GAAD vs AFP | 26 | 29 | 72.4 | 20.7 | 51.7 (33.3, 71.4) | <0.001 |
| US+AFP vs US | 23 | 24 | 70.8 | 66.7 | 4.2 (0.0, 11.5) | 0.357 |
| US+AFP vs AFP | 21 | 22 | 68.2 | 27.3 | 40.9 (20.8, 61.9) | <0.001 |
| US vs AFP | 21 | 22 | 63.6 | 27.3 | 36.4 (12.5, 61.9) | 0.004 |

*Sensitivity is detection among all HCC-positive surveillance episodes. Difference = first − second sensitivity (percentage points), with its 95% CI in parentheses; strategies are ordered US+GAAD, GAAD, US+AFP, US, AFP, with the first-named in each row the higher-ranked, so a positive value means it detects more. Paired sensitivities differ from the marginal values in Table 2 and Figure 4. 95% CIs and two-sided p are from a patient-clustered bootstrap (10,000 resamples). Comparisons are exploratory given the low event rate and possible underestimation of false negatives. AFP, α-fetoprotein; CI, confidence interval; GAAD, gender, age, AFP and des-γ-carboxy prothrombin (PIVKA-II) algorithm; HCC, hepatocellular carcinoma; US, ultrasound.*

**Table S5:**
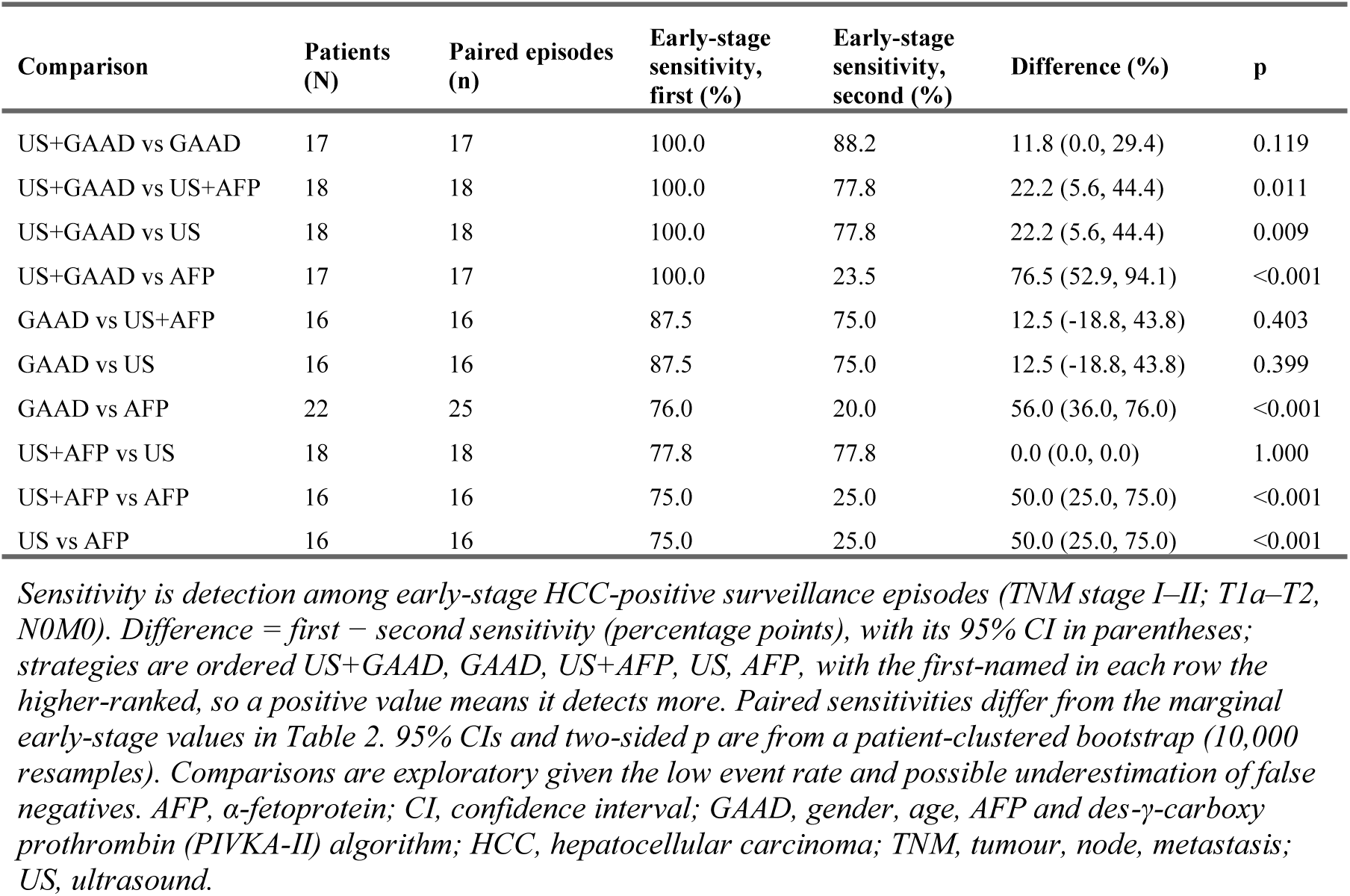
Paired comparison of early-stage sensitivity between surveillance strategies.

**Figure S2.**
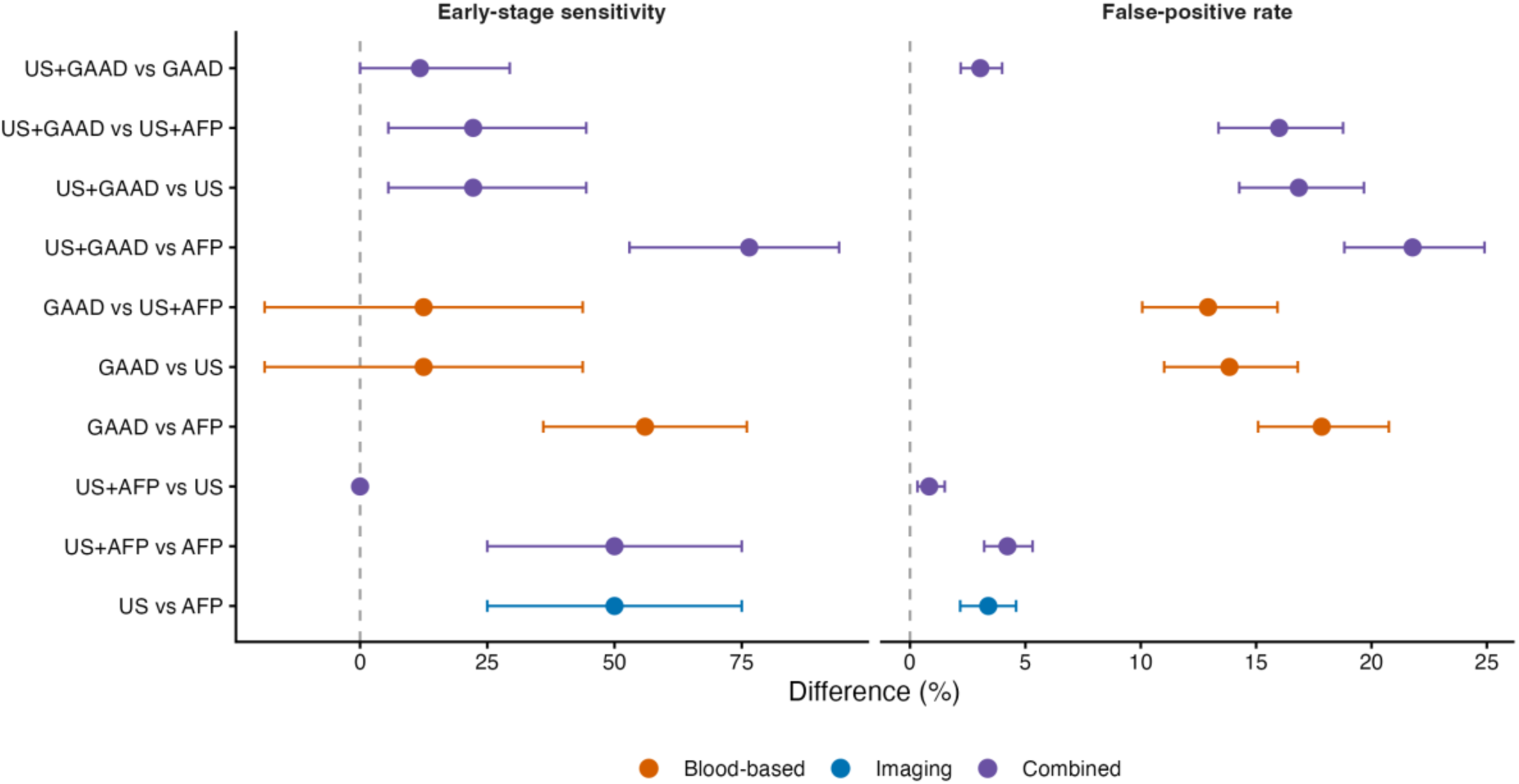
Paired differences in early-stage sensitivity and false-positive rate between surveillance strategies. Each point is the paired difference (first − second strategy) in (A) sensitivity for early-stage HCC (TNM stage I–II) and (B) false-positive rate, with 95% confidence intervals from a patient-clustered bootstrap (10,000 resamples), restricted to episodes where both strategies were evaluable. Strategies are ordered US+GAAD, GAAD, US+AFP, US, AFP, with the first-named in each comparison the higher-ranked, so a positive value means the first strategy detects more (A) or yields more false positives (B). Points are coloured by the modality of the first strategy (blood-based, imaging, combined). Early-stage sensitivity comparisons are exploratory. AFP, α-fetoprotein; CI, confidence interval; GAAD, gender, age, AFP and des-γ-carboxy prothrombin (PIVKA-II) algorithm; HCC, hepatocellular carcinoma; TNM, tumour, node, metastasis; US, ultrasound.

**Table S6:** False-positive rates across surveillance strategies.

| **Strategy** | **False-positive eligible tests** | **False positives** | **False-positive rate (%)** |
|---|---|---|---|
| US+GAAD | 1,749 | 401 | 22.9 |
| GAAD | 1,931 | 361 | 18.7 |
| US+AFP | 1,807 | 99 | 5.5 |
| US | 2,017 | 83 | 4.1 |
| AFP | 2,042 | 17 | 0.8 |

*FPR (1 − specificity) = FP ÷ FP-eligible tests (evaluable tests classified as no HCC). Combinations positive if either component positive. AFP, α-fetoprotein; FPR, false-positive rate; GAAD, gender, age, AFP and des-γ-carboxy prothrombin (PIVKA-II) algorithm; HCC, hepatocellular carcinoma; US, ultrasound.*

**Table S7:** Paired comparison of false-positive rate between surveillance strategies.

| **Comparison** | **Patients (N)** | **Paired episodes (n)** | **FPR, first (%)** | **FPR, second (%)** | **Difference (%)** | **p** |
|---|---|---|---|---|---|---|
| US+GAAD vs GAAD | 605 | 1740 | 22.5 | 19.5 | 3.0 (2.2, 4.0) | <0.001 |
| US+GAAD vs US+AFP | 604 | 1719 | 21.7 | 5.7 | 16.0 (13.4, 18.8) | <0.001 |
| US+GAAD vs US | 605 | 1721 | 21.7 | 4.8 | 16.9 (14.3, 19.7) | <0.001 |
| US+GAAD vs AFP | 605 | 1740 | 22.6 | 0.9 | 21.8 (18.8, 24.9) | <0.001 |
| GAAD vs US+AFP | 604 | 1711 | 18.2 | 5.3 | 12.9 (10.1, 15.9) | <0.001 |
| GAAD vs US | 604 | 1712 | 18.2 | 4.3 | 13.8 (11.0, 16.8) | <0.001 |
| GAAD vs AFP | 619 | 1928 | 18.7 | 0.9 | 17.8 (15.1, 20.8) | <0.001 |
| US+AFP vs US | 620 | 1806 | 5.4 | 4.6 | 0.8 (0.3, 1.5) | <0.001 |
| US+AFP vs AFP | 621 | 1800 | 5.1 | 0.9 | 4.2 (3.2, 5.3) | <0.001 |
| US vs AFP | 620 | 1799 | 4.2 | 0.8 | 3.4 (2.2, 4.6) | <0.001 |

*FPR is proportion of positive tests among HCC-negative surveillance episodes (1 − specificity). Difference = first − second FPR (percentage points), with its 95% CI in parentheses; strategies are ordered US+GAAD, GAAD, US+AFP, US, AFP, with the first-named in each row the higher-ranked, so a positive value means it yields more false positives. Paired FPR differ from the marginal values in Figure 4. 95% CIs and two-sided p are from a patient-clustered bootstrap (10,000 resamples). AFP, α-fetoprotein; CI, confidence interval; FPR, false-positive rate; GAAD, gender, age, AFP and des-γ-carboxy prothrombin (PIVKA-II) algorithm; HCC, hepatocellular carcinoma; US, ultrasound.*

**Table S8:** Surveillance testing summary by HCC status.

| **Characteristic** | **Overall**<br>N = 2,353<sup>1</sup> | **No HCC**<br>N = 2,147<sup>1</sup> | **HCC**<br>N = 91<sup>1</sup> | **Inconclusive**<br>N = 115<sup>1</sup> |
|---|---|---|---|---|
| **Blood test attended** | 2,112.0 (90.2%) | 1,930.0 (90.3%) | 84.0 (93.3%) | 98.0 (85.2%) |
| **GAAD score** |  |  |  |  |
| Median (IQR) | 1.2 (0.5, 2.3) | 1.1 (0.5, 2.2) | 3.4 (2.1, 5.5) | 2.0 (0.9, 3.0) |
| Min-Max | 0.0-10.0 | 0.0-9.7 | 0.4-10.0 | 0.1-8.1 |
| **AFP value (kU/L)** |  |  |  |  |
| Median (IQR) | 3.0 (3.0, 3.4) | 3.0 (3.0, 3.3) | 3.0 (3.0, 4.6) | 3.0 (3.0, 4.4) |
| Min-Max | 3.0-3,621.0 | 3.0-18.5 | 3.0-3,621.0 | 3.0-44.9 |
| **PIVKA-II value (ng/mL)** |  |  |  |  |
| Median (IQR) | 22.3 (17.3, 38.5) | 21.7 (17.0, 35.5) | 61.8 (32.0, 132.0) | 27.5 (21.3, 50.8) |
| Min-Max | 5.0-12,000.0 | 5.0-7,206.0 | 10.5-12,000.0 | 11.1-611.0 |
| **GAAD result** |  |  |  |  |
| Negative (<2.57) | 1,585.0 (78.4%) | 1,494.0 (80.9%) | 30.0 (38.5%) | 61.0 (63.5%) |
| Positive (≥2.57) | 436.0 (21.6%) | 353.0 (19.1%) | 48.0 (61.5%) | 35.0 (36.5%) |
| **AFP result** |  |  |  |  |
| Negative (<10 kU/L) | 2,070.0 (98.4%) | 1,906.0 (99.1%) | 72.0 (86.7%) | 92.0 (94.8%) |
| Positive (≥0 kU/L) | 34.0 (1.6%) | 18.0 (0.9%) | 11.0 (13.3%) | 5.0 (5.2%) |
| **Surveillance imaging attended** | 2,196.0 (97.5%) | 2,024.0 (97.8%) | 74.0 (98.7%) | 98.0 (90.7%) |
| **Surveillance imaging modality** |  |  |  |  |
| US | 2,088.0 (95.1%) | 1,960.0 (96.8%) | 57.0 (77.0%) | 71.0 (72.4%) |
| MR | 80.0 (3.6%) | 40.0 (2.0%) | 17.0 (23.0%) | 23.0 (23.5%) |
| CT | 28.0 (1.3%) | 24.0 (1.2%) | 0.0 (0.0%) | 4.0 (4.1%) |
| **Surveillance imaging result** |  |  |  |  |
| Negative (US-1/LR-1/LR-2/LR-M) | 2,006.0 (91.5%) | 1,904.0 (94.2%) | 40.0 (54.1%) | 62.0 (63.9%) |
| Positive (US-3/LR-4/LR-5) | 119.0 (5.4%) | 84.0 (4.2%) | 29.0 (39.2%) | 6.0 (6.2%) |
| Intermediate (US-2/LR-3/LR-NC) | 67.0 (3.1%) | 33.0 (1.6%) | 5.0 (6.8%) | 29.0 (29.9%) |
| **US visualisation score** |  |  |  |  |
| A | 1,426.0 (68.4%) | 1,331.0 (68.0%) | 43.0 (75.4%) | 52.0 (74.3%) |
| B | 577.0 (27.7%) | 555.0 (28.3%) | 10.0 (17.5%) | 12.0 (17.1%) |
| C | 82.0 (3.9%) | 72.0 (3.7%) | 4.0 (7.0%) | 6.0 (8.6%) |
| **Confirmatory imaging attended** | 484.0 (97.8%) | 422.0 (98.1%) | 40.0 (97.6%) | 22.0 (91.7%) |
| **Confirmatory imaging modality** |  |  |  |  |
| MR | 428.0 (87.3%) | 367.0 (86.2%) | 41.0 (100.0%) | 20.0 (87.0%) |
| CT | 62.0 (12.7%) | 59.0 (13.8%) | 0.0 (0.0%) | 3.0 (13.0%) |
| **Confirmatory imaging result** |  |  |  |  |
| Negative (LR-1/LR-2/LR-M) | 414.0 (86.1%) | 400.0 (95.0%) | 5.0 (13.2%) | 9.0 (40.9%) |
| Positive (LR-4/LR-5) | 28.0 (5.8%) | 0.0 (0.0%) | 26.0 (68.4%) | 2.0 (9.1%) |
| Intermediate (LR-3/LR-NC) | 39.0 (8.1%) | 21.0 (5.0%) | 7.0 (18.4%) | 11.0 (50.0%) |
| **Total MR/CT (surveillance + confirmatory)** |  |  |  |  |
| MR | 497.0 (84.8%) | 398.0 (82.9%) | 56.0 (100.0%) | 43.0 (86.0%) |
| CT | 89.0 (15.2%) | 82.0 (17.1%) | 0.0 (0.0%) | 7.0 (14.0%) |

*<sup>1</sup>n (%) unless stated; continuous variables are median (IQR). N values are surveillance episodes; result percentages exclude missing tests. AFP, α-fetoprotein; CT, computed tomography; GAAD, gender, age, AFP and des-γ-carboxy prothrombin (PIVKA-II) algorithm; HCC, hepatocellular carcinoma; IQR, interquartile range; LI-RADS, Liver Imaging Reporting and Data System; MR, magnetic resonance; US, ultrasound.*

**Table S9:** Surveillance adherence and outcomes by HCC status.

| **Measure** | **Overall (n=657)** | **No HCC (n=582)** | **HCC (n=31)** | **Inconclusive (n=44)** |
|---|---|---|---|---|
| **Duration in study, months** |  |  |  |  |
| Median (IQR) | 25.3 (19.6, 28.1) | 25.8 (21.2, 28.4) | 10.6 (2.8, 16.4) | 19.7 (7.7, 24.9) |
| Min-Max | 0.6-34.3 | 0.8-34.3 | 0.6-26.8 | 1.3-29.7 |
| **≥1 positive test during follow-up** |  |  |  |  |
| GAAD | 201 (30.6%) | 163 (28.0%) | 22 (71.0%) | 16 (36.4%) |
| US | 93 (14.2%) | 70 (12.0%) | 18 (58.1%) | 5 (11.4%) |
| AFP | 23 (3.5%) | 11 (1.9%) | 8 (25.8%) | 4 (9.1%) |
| **Baseline adherence (scans in prior 12 months)** |  |  |  |  |
| 0 | 37 (6.7%) | 31 (6.4%) | 2 (7.7%) | 4 (11.4%) |
| 1 | 178 (32.4%) | 157 (32.2%) | 7 (26.9%) | 14 (40.0%) |
| ≥2 | 334 (60.8%) | 300 (61.5%) | 17 (65.4%) | 17 (48.6%) |
| **Annualised test rate** |  |  |  |  |
| AFP/GAAD |  |  |  |  |
| Median (IQR) | 1.9 (1.6, 2.2) | 1.9 (1.6, 2.2) | 3.0 (2.4, 6.7) | 1.9 (1.1, 2.5) |
| < 1 | 55 (8.4%) | 45 (7.7%) | 1 (3.2%) | 9 (20.5%) |
| [1,2) | 341 (51.9%) | 322 (55.3%) | 5 (16.1%) | 14 (31.8%) |
| ≥2 | 261 (39.7%) | 215 (36.9%) | 25 (80.6%) | 21 (47.7%) |
| Surveillance imaging |  |  |  |  |
| Median (IQR) | 1.9 (1.7, 2.2) | 1.9 (1.7, 2.1) | 3.1 (2.6, 5.9) | 2.0 (1.3, 2.5) |
| < 1 | 30 (4.6%) | 19 (3.3%) | 1 (3.2%) | 10 (22.7%) |
| [1,2) | 351 (53.4%) | 337 (57.9%) | 2 (6.5%) | 12 (27.3%) |
| ≥2 | 276 (42.0%) | 226 (38.8%) | 28 (90.3%) | 22 (50.0%) |
| All imaging |  |  |  |  |
| Median (IQR) | 2.2 (1.9, 2.8) | 2.2 (1.9, 2.7) | 5.0 (3.4, 11.9) | 2.3 (1.3, 3.1) |
| < 1 | 25 (3.8%) | 14 (2.4%) | 1 (3.2%) | 10 (22.7%) |
| [1,2) | 213 (32.4%) | 209 (35.9%) | 0 (0.0%) | 4 (9.1%) |
| ≥2 | 419 (63.8%) | 359 (61.7%) | 30 (96.8%) | 30 (68.2%) |
| **Proportion of time covered (PTC, %)** |  |  |  |  |
| AFP/GAAD | 84.9 (68.2, 94.1) | 85.2 (69.2, 93.5) | 91.3 (67.2, 100.0) | 78.1 (55.0, 95.3) |
| Surveillance imaging | 91.3 (79.1, 97.2) | 91.0 (80.2, 96.9) | 98.6 (90.7, 100.0) | 80.0 (54.6, 99.9) |
| All imaging | 94.8 (84.6, 98.8) | 94.7 (85.5, 98.5) | 99.1 (93.1, 100.0) | 90.9 (62.0, 100.0) |
| **Overall PTC (%)** |  |  |  |  |
| AFP/GAAD | 78.9 | 79.5 | 72.4 | 70.7 |
| Surveillance imaging | 85.2 | 85.7 | 91.3 | 72.6 |
| All imaging | 88.3 | 88.8 | 92.1 | 77.4 |
| **Surveillance outcome** |  |  |  |  |
| Active in surveillance | 555 (84.5%) | 528 (90.7%) | 0 (0.0%) | 27 (61.4%) |
| Died | 36 (5.5%) | 28 (4.8%) | 0 (0.0%) | 8 (18.2%) |
| Discontinued | 35 (5.3%) | 26 (4.5%) | 0 (0.0%) | 9 (20.5%) |
| HCC diagnosed | 31 (4.7%) | 0 (0.0%) | 31 (100.0%) | 0 (0.0%) |

*<sup>1</sup>n (%) unless stated; continuous variables are median (IQR). N values are patients. PTC is covered time divided by the surveillance period per patient; overall PTC is the time-weighted population average. AFP, α-fetoprotein; GAAD, gender, age, AFP and des-γ-carboxy prothrombin (PIVKA-II) algorithm; HCC, hepatocellular carcinoma; IQR, interquartile range; PTC, proportion of time covered; US, ultrasound.*

**Table S10:**
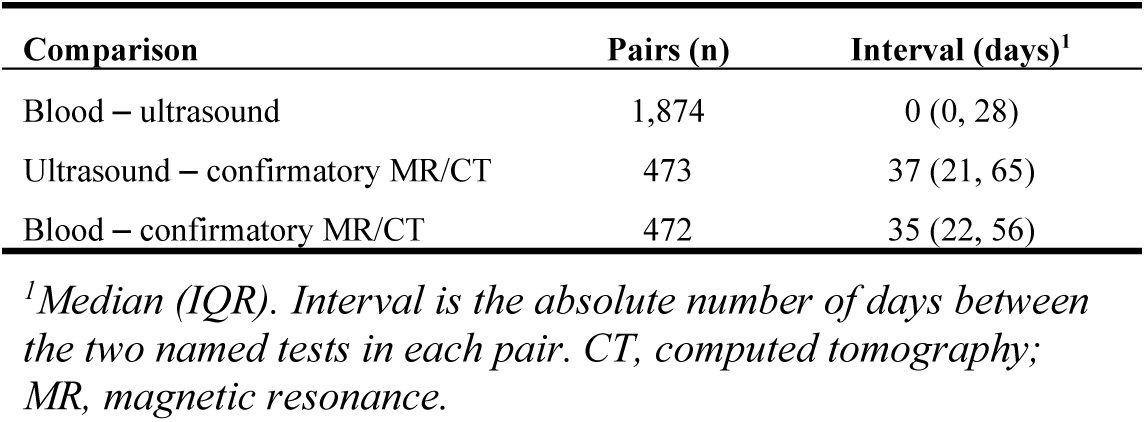
Time interval between paired index and reference standard tests.

| **Comparison** | **Pairs (n)** | **Interval (days)<sup>1</sup>** |
|---|---|---|
| Blood – ultrasound | 1,874 | 0 (0, 28) |
| Ultrasound – confirmatory MR/CT | 473 | 37 (21, 65) |
| Blood – confirmatory MR/CT | 472 | 35 (22, 56) |

*<sup>1</sup>Median (IQR). Interval is the absolute number of days between the two named tests in each pair. CT, computed tomography; MR, magnetic resonance.*

**Figure S3:**
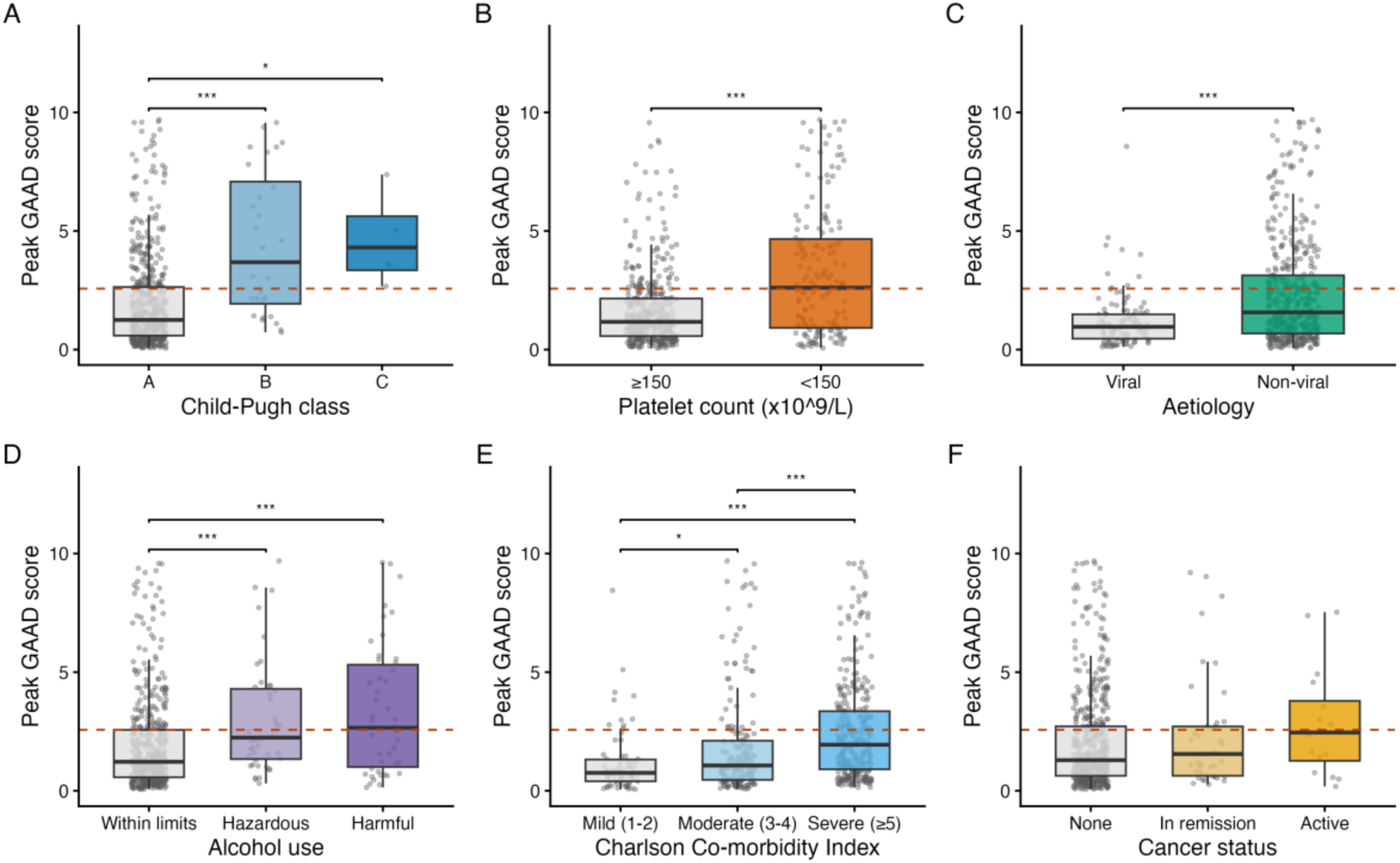
Peak GAAD score across baseline groups in patients classified as no HCC. Among patients classified as no HCC who underwent GAAD testing, peak GAAD score is shown by (A) Child-Pugh class, (B) platelet count (≥150 vs <150 ×10^9^/L), (C) aetiology (viral vs non-viral), (D) alcohol use (within limits <14 units/week; hazardous 14–35 [women] or 14–50 [men]; harmful >35 [women] or >50 [men]), (E) Charlson Co-morbidity Index band (mild 1–2, moderate 3–4, severe ≥5) and (F) cancer status. Boxes show median (IQR) over individual patient points; the dashed line marks the ≥2.57 cut-off. Groups were compared by Kruskal–Wallis test with pairwise Wilcoxon rank-sum tests; significant pairwise differences are shown as brackets (* p<0.05, ** p<0.01, *** p<0.001; non-significant pairs omitted). This analysis is exploratory and hypothesis-generating; p values are not adjusted for multiple comparisons. GAAD, gender, age, AFP and des-γ-carboxy prothrombin (PIVKA-II) algorithm; HCC, hepatocellular carcinoma; IQR, interquartile range.

**Figure S4:**
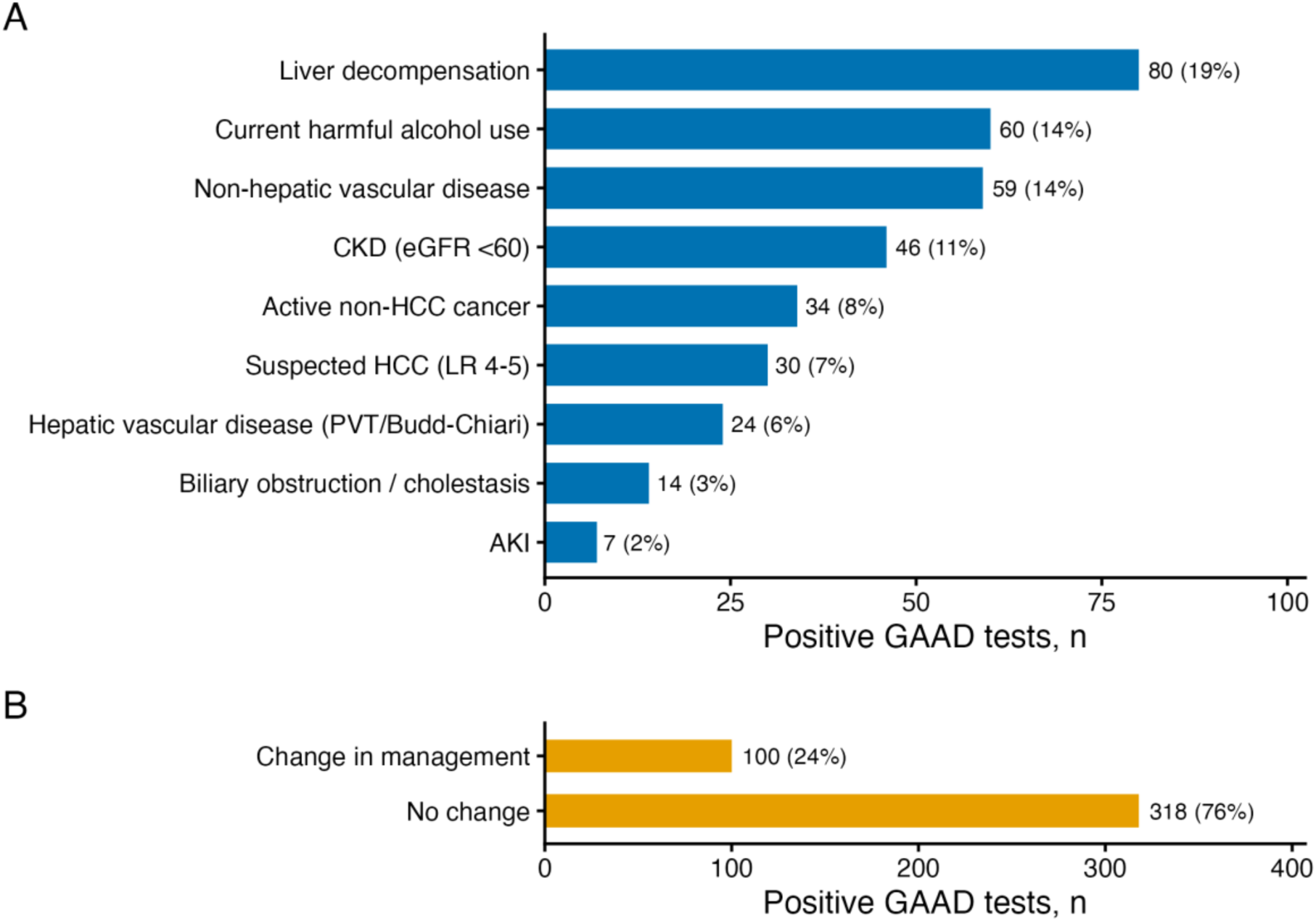
Pathology present at the point of GAAD positivity and impact on management. Among positive GAAD tests (≥2.57): (A) n (%) where each pathology category was present and potentially contributory (categories not mutually exclusive). (B) whether the positive GAAD led to a change in management (monitoring, treatment or referral) versus no change. AKI, acute kidney injury; CKD, chronic kidney disease; eGFR, estimated glomerular filtration rate; GAAD, gender, age, AFP and des-γ-carboxy prothrombin (PIVKA-II) algorithm; HCC, hepatocellular carcinoma; LI-RADS (LR), Liver Imaging Reporting and Data System; PVT, portal vein thrombosis.

**Figure S5:**
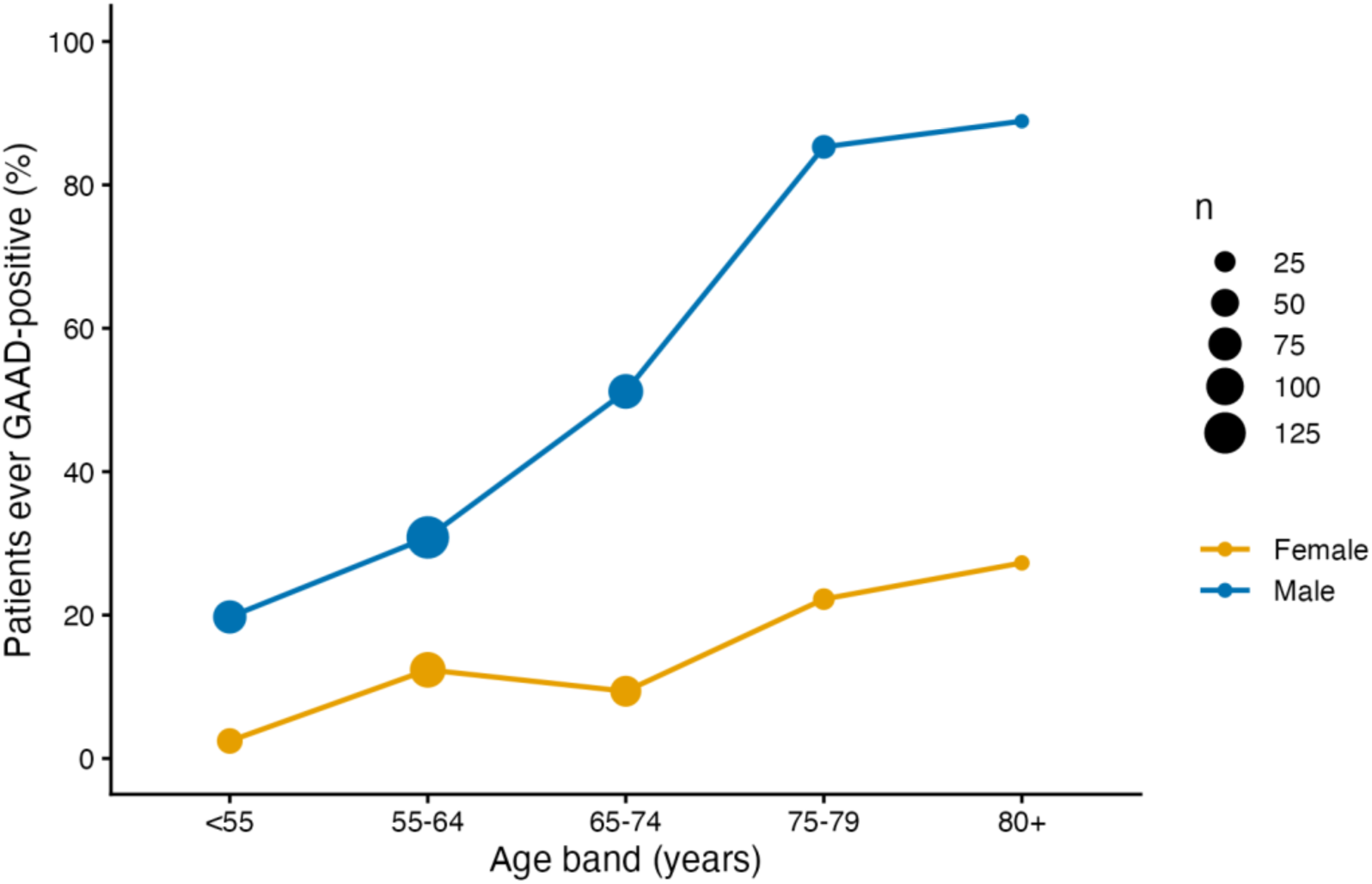
Patients ever GAAD-positive across age and sex in the absence of HCC. Proportion of patients classified as no HCC who were ever GAAD-positive during surveillance, by age band and sex. Points are sized by the number of patients in each cell. Because GAAD incorporates age and sex, the proportion ever positive in older men rises towards 90%, indicating positivity due to demographics rather than true disease. This analysis was exploratory and per-cell numbers are small, so estimates are imprecise, particularly at the age extremes. GAAD, gender, age, AFP and des-γ-carboxy prothrombin (PIVKA-II) algorithm; HCC, hepatocellular carcinoma.

**Table S11:** Peak surveillance biomarkers in GAAD-negative HCC cases.

| **Case** | **Age range** | **Sex** | **Peak AFP (kU/L)** | **Peak PIVKA-II (ng/mL)** | **Peak GAAD score** |
|---|---|---|---|---|---|
| Case 1 | 66–70 | Female | 5.1 | 50.0 | 1.67 |
| Case 2 | 71–75 | Female | 3.9 | 70.1 | 1.99 |
| Case 3 | 76–80 | Male | 3.0 | 17.8 | 2.12 |
| Case 4 | 61–65 | Male | 3.0 | 36.9 | 2.15 |
| Case 5 | 71–75 | Male | 3.0 | 22.9 | 2.21 |
| Case 6 | 66–70 | Male | 3.0 | 34.3 | 2.24 |
| Case 7 | 66–70 | Male | 3.0 | 32.3 | 2.46 |

*Patients with HCC in whom GAAD remained negative throughout surveillance period. GAAD positive (≥2.57); all cases scored below this. Peak values are the maxima over surveillance to HCC diagnosis (may fall on different visits). Exploratory analysis. AFP, α-fetoprotein; GAAD, gender, age, AFP and des-γ-carboxy prothrombin (PIVKA-II) algorithm; HCC, hepatocellular carcinoma.*

**Table S12:** Discordant cases with raised AFP but negative GAAD.

| **Case** | **Age range** | **Sex** | **Discordant tests** | **Max AFP (kU/L)** | **Peak PIVKA-II (ng/mL)** | **Peak GAAD** | **Outcome** |
|---|---|---|---|---|---|---|---|
| Case 1 | 41–45 | Female | 1 | 10.1 | 41.6 | 0.70 | No HCC |
| Case 2 | 51–55 | Female | 2 | 10.3 | 31.6 | 0.81 | No HCC |
| Case 3 | 56–60 | Female | 1 | 10.3 | 45.8 | 1.55 | No HCC |
| Case 4 | 56–60 | Female | 1 | 10.2 | 83.9 | 2.54 | No HCC |
| Case 5 | 31–35 | Male | 2 | 15.4 | 15.7 | 0.91 | No HCC |
| Case 6 | 41–45 | Male | 1 | 10.4 | 33.5 | 2.04 | No HCC |
| Case 7 | 41–45 | Male | 1 | 10.2 | 34.7 | 2.16 | Inconclusive |
| Case 8 | 46–50 | Male | 2 | 14.4 | 19.1 | 2.14 | No HCC |

*Blood tests within follow-up with AFP ≥10 kU/L but a negative GAAD score (<2.57); one row per patient. Discordant tests, the number of such AFP-positive, GAAD-negative tests per patient. Peak values are the maxima over the window and may fall on different visits. Exploratory analysis. AFP, α-fetoprotein; GAAD, gender, age, AFP and des-γ-carboxy prothrombin (PIVKA-II) algorithm; HCC, hepatocellular carcinoma.*

**Table S13:** Lead-time from first positive surveillance test to HCC diagnosis.

| **Test** | **HCC cases tested (n)** | **Positive (n)** | **Median (IQR) [range] months** | **Mean (SD) months** |
|---|---|---|---|---|
| AFP | 30 | 8 | 1.0 (0.5–1.6) [0.0–9.1] | 1.9 (3.0) |
| GAAD | 29 | 22 | 2.1 (1.1–9.0) [0.2–15.1] | 5.2 (5.0) |
| US | 30 | 18 | 1.6 (1.0–3.9) [0.0–15.3] | 3.5 (4.3) |

*Lead-time, interval from first positive test to HCC diagnosis, among cases positive by that test (populations differ by test). Secondary analysis. AFP, α-fetoprotein; GAAD, gender, age, AFP and des-γ-carboxy prothrombin (PIVKA-II) algorithm; HCC, hepatocellular carcinoma; IQR, interquartile range; SD, standard deviation; US, ultrasound.*

**Figure S6:**
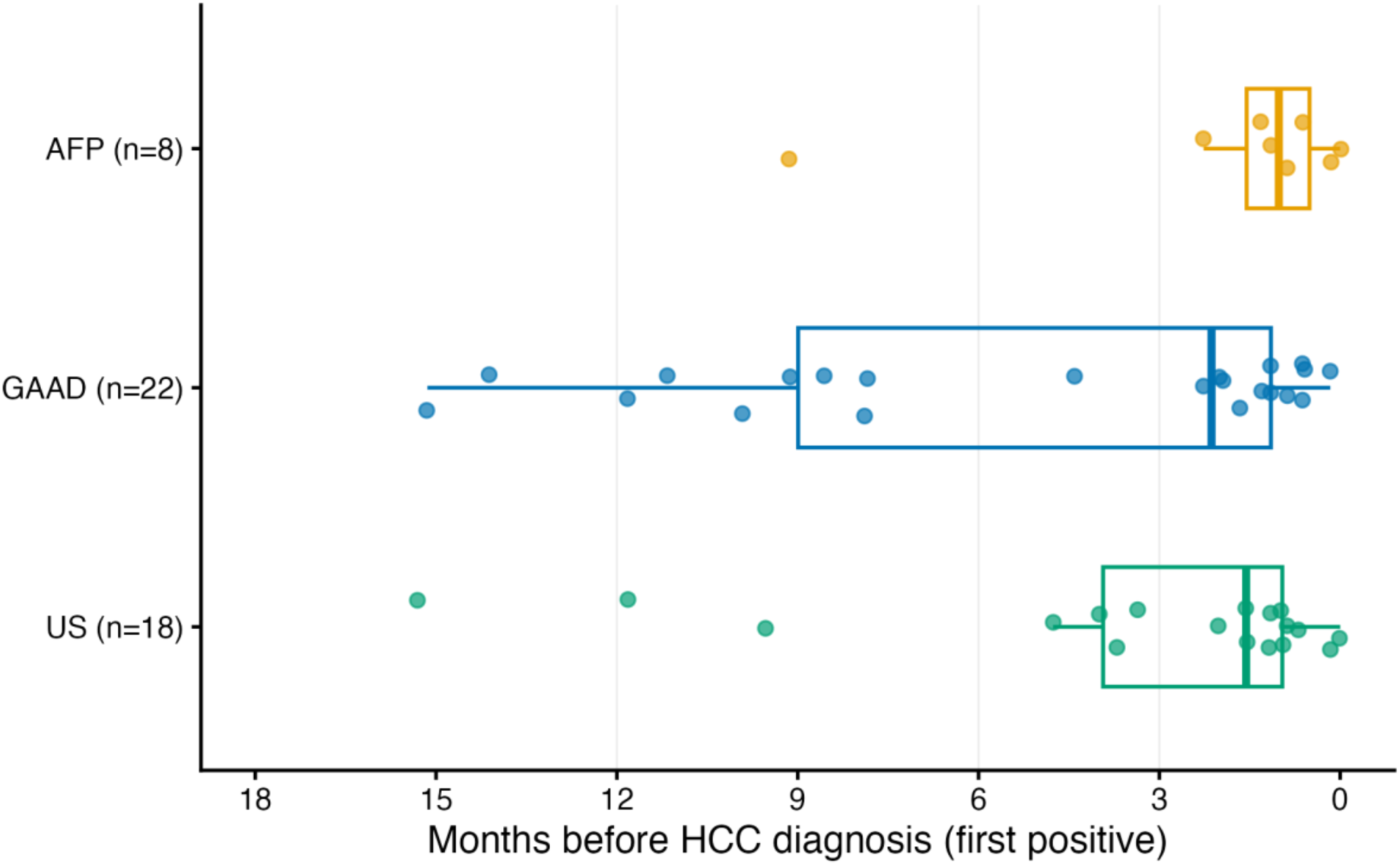
Distribution of the lead-time from first positive test to HCC diagnosis. For each test (AFP, GAAD, US), every HCC case in whom that test turned positive (n) contributes one point at the time before diagnosis of its first positive result; boxes show the median (IQR). Time runs toward diagnosis at the right (0 months), with vertical reference lines at 3, 6 and 12 months. A distribution further from diagnosis indicates a test that tends to turn positive earlier; cases in whom a test never turned positive do not contribute a point. Exploratory analysis. Detected cases differ by test. AFP, α-fetoprotein; GAAD, gender, age, AFP and des-γ-carboxy prothrombin (PIVKA-II) algorithm; HCC, hepatocellular carcinoma; IQR, interquartile range; US, ultrasound.

**Figure S7:**
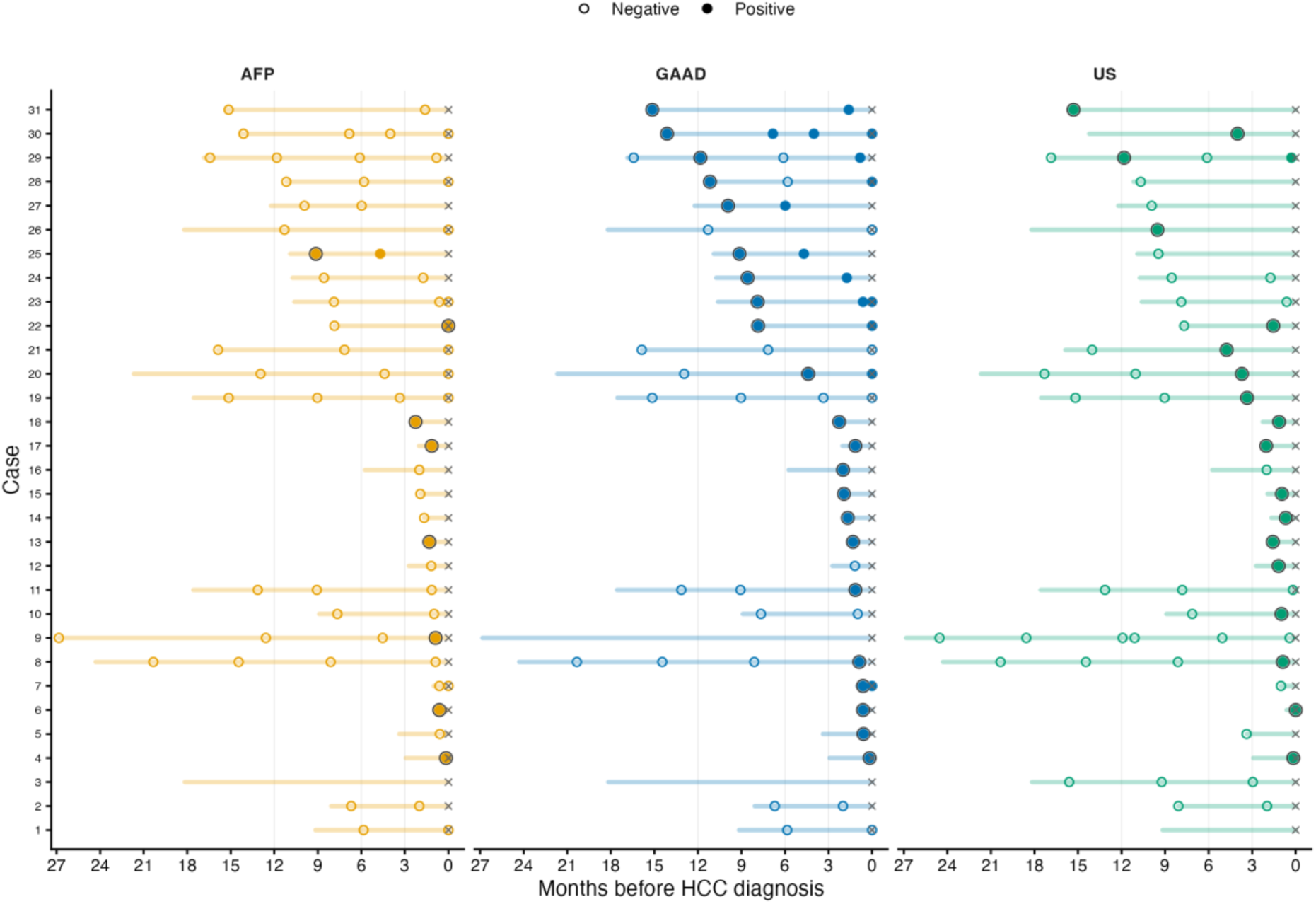
Individual surveillance timelines for HCC cases before diagnosis. Each case occupies one row, shared across the three panels (AFP, GAAD, US) so tests can be compared. The faint track is the surveillance period (enrolment to diagnosis), the same length in all panels; each test occasion is a point (open, negative; filled, positive), the ring marks the first positive, and the cross at 0 months the HCC diagnosis. Cases are ordered by earliest positive across any test; a track with no points indicates the test was not performed. AFP, α-fetoprotein; GAAD, gender, age, AFP and des-γ-carboxy prothrombin (PIVKA-II) algorithm; HCC, hepatocellular carcinoma; US, ultrasound.

**Table S14:** Incremental HCC detection by GAAD over routine surveillance.

| **Measure** | **n** |
|---|---|
| HCC diagnosed during surveillance | 31 |
| Detected by routine care (US ± AFP) | 20 |
| Additional detections unique to GAAD | 8 |
| Curative treatment allocation | 4 |
| Ablation | 1 |
| Resection | 2 |
| Transplant | 1 |
| Non-curative treatment allocation | 4 |
| Chemoembolisation | 1 |
| Palliative | 3 |
| No surveillance test positive (diagnosed on CT/MR) | 3 |

*AFP, α-fetoprotein; CT, computed tomography; GAAD, gender, age, AFP and des-γ-carboxy prothrombin (PIVKA-II) algorithm; HCC, hepatocellular carcinoma; MR, magnetic resonance; US, ultrasound.*

**Figure S8:**
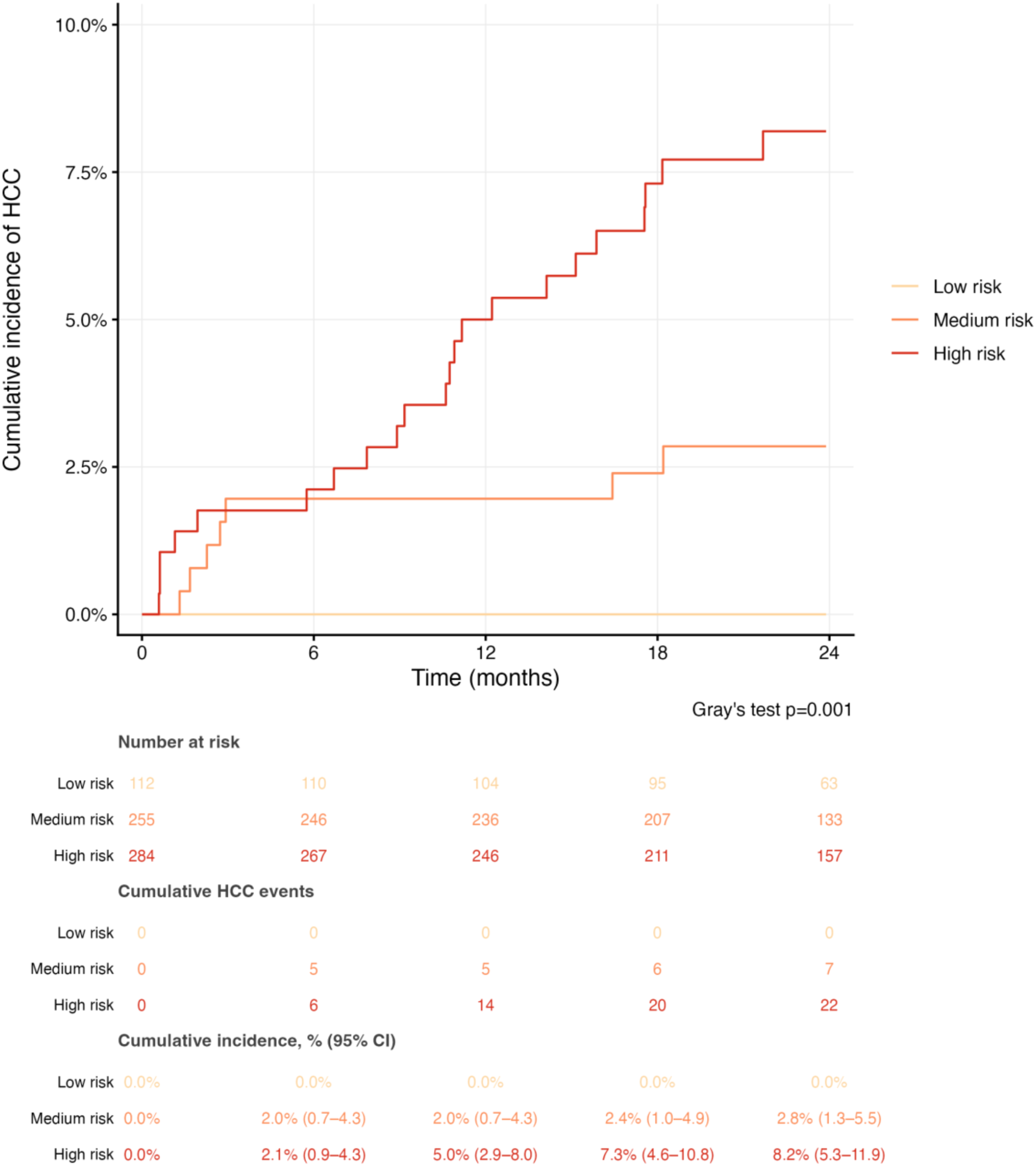
Cumulative incidence of HCC by baseline aMAP risk category. Competing-risks cumulative incidence (death as a competing event) over 24 months for low (aMAP <50), medium (50–60) and high (≥60) risk groups, compared by Gray’s test. Tables below show the number at risk, cumulative HCC events and cumulative incidence (% [95% CI]) per group. Follow-up was censored at 24 months; two further HCC (of 31) occurred just beyond it (24.3 and 24.4 months) and are excluded. Both were in higher-risk groups (one medium, one high). aMAP, age, male sex, albumin-bilirubin and platelets risk score; CI, confidence interval; HCC, hepatocellular carcinoma.

